# Frequent, asymptomatic sampling and sensitive sequencing assays required to infer infection dynamics from *P. falciparum* genetic data

**DOI:** 10.64898/2026.12.20.26371067

**Authors:** Cassia Wagner, Jared Honeycutt, Sophia H. Maxfield, Saki Takahashi, Joaniter I. Nankabirwa, John Rek, Jessica Briggs, Moses Kamya, Grant Dorsey, Prasanna Jagannathan, Trevor Bedford, Isabel Rodríguez-Barraquer, Bryan Greenhouse

## Abstract

*P. falciparum* infections inferred from pathogen sequence data are used to measure transmission dynamics, assess therapeutic and vaccine efficacy, and characterize the development of naturally acquired immunity to malaria, which provides near complete protection from symptomatic disease. However, best practices for reconstructing accurate infection histories from amplicon sequencing remain unclear. Here, we report results of longitudinal DNA sequencing of a highly polymorphic region of the apical membrane antigen 1 (*AMA1*) gene in 1065 *P. falciparum* infected blood samples from 83 individuals in a birth cohort in Uganda, followed for 4 years on average and spanning a range of transmission intensities. Using these data to infer infection histories and antigen-specific exposure, we found little evidence of immunity accumulating with infection number or antigen-specific exposures, contrary to what epidemiological patterns would predict. To understand whether study design could account for this null result, we built a multi-locus, multi-allele, longitudinal model of blood-stage *P. falciparum* infections. Simulations demonstrated that incident infections can only be accurately inferred with frequent, active, asymptomatic case detection, and/or using sequencing assays which have low limits of detection. Evidence of anti-parasite immunity increasing with infection number can be recovered when either of these criteria are present. These results highlight key constraints on the use of pathogen sequencing to study malaria immunity and provide guidance for designing genomic epidemiology studies capable of resolving infection histories.

## Introduction

Over the past decade, gains made against malaria earlier this century have leveled off ^1^. The COVID-19 pandemic interrupted control efforts ^1–5^; parasite resistance to artemisinin and partner drugs grows ^6–14^, and changes in vector biology, including insecticide resistance ^15–24^ and increasing daytime biting, are thwarting mosquito control efforts ^25–29^. While the rollout of malaria vaccines marks an important milestone in the fight against *P. falciparum*, vaccine efficacy does not approach the near complete protection from symptomatic malaria provided by naturally acquired immunity ^30–32^. These challenges highlight the importance of longitudinal studies in endemic settings which can quantify parasite infection rates and outcomes to measure transmission dynamics ^33,34^ and illuminate the interplay between parasite and host^35–38^ that underlies naturally acquired and vaccine-induced immunity^39–41^.

Clinical phenotypes of immunity are particularly challenging to measure due to the spectrum of outcomes, stochastic nature of the host response to infection, and high potential for confounding with prior exposure ^42–44^. While detailed cohort studies can mitigate some of these challenges, a fundamental limitation is disentangling repeated infections from persistent ones. An individual observed to be parasitemic at sequential timepoints could have acquired a single, persistent infection, new infections at each timepoint, or any combination. In high-transmission settings, individuals often harbor multiple, genetically distinct parasites in a single infection and experience overlapping infections throughout the year ^33,34,45,46^. Increasing age and transmission intensity are consistently associated with measures of anti-disease and anti-parasite immunity, including fewer severe malaria cases, lower probability of symptomatic malaria, higher fever thresholds, and lower parasite densities ^47–54^, but the mechanisms are unclear. Without resolving infections, disentangling a central question in malaria immunology remains extremely difficult: is naturally acquired immunity primarily strain-transcendent, driven by repeated infections alone, or strain specific, requiring exposure to genetically diverse parasites due to limited cross-immunity? A growing body of work suggests that immunity to malaria is at least partially strain-specific ^35–38,41,43,44,55–57^. However, observable effects of strain specificity wane quickly, and their contribution to long-term immune protection is unclear ^58^.

Pathogen sequencing offers an ideal tool to study these questions as it can resolve unique *P. falciparum* clones within infections and track them longitudinally ^33,34,59–61^. Since sequencing records the genetic composition of infecting parasites, it has the potential to delineate antigen-specific exposure from repeated exposure alone. However, realizing this potential depends on a prerequisite that has received little scrutiny: how accurately can parasite infection histories actually be reconstructed from longitudinal sequence data? What types of sequencing and cohort sampling approaches are necessary to reliably detect incident infections?

In this manuscript, we address these questions using longitudinal blood samples collected with active and passive surveillance from a near-birth cohort spanning three rural Ugandan sub-counties and a range of *P. falciparum* transmission intensities. We employed amplicon deep sequencing to profile the apical membrane antigen 1 (*AMA1*) haplotypes in parasite(+) samples and reconstructed infection histories. We then used inferred infections to evaluate the development of anti-disease and anti-parasite immunity with general and antigen-specific exposure. To contextualize our results and develop best practices for applying amplicon sequencing to questions in malaria immunity, we built a multi-locus, multi-allele, longitudinal model of blood-stage *P. falciparum* infections. Using this framework, we identified study designs in which amplicon sequencing can reliably infer incident infections.

## Results

### Characterizing the development of immunity in a near-birth cohort

To quantify the contribution of general versus antigen-specific exposure on development of immunity to malaria, we leveraged a near-birth cohort that actively followed 83 children between 2011-2019 in Uganda, recording symptomatic and asymptomatic malaria infections. The birth cohort was nested in a larger, longitudinal study containing households from three sub-counties with varying *P. falciparum* transmission intensities, as quantified by monthly household mosquito light trapping ^62,63^. The birth cohort included any children with at least two detected *P. falciparum* infections who were enrolled at under 1 year of age and followed until at least age 2. Parasitemia was identified via passive and active case detection (routine visits every 1-3 months), using microscopy and a LAMP assay (approximate sensitivity of 1 parasite/µL) to capture as many infections as possible. Substantial heterogeneity in the number of parasitemia episodes was found between study sites, consistent with differing transmission intensities, and among individuals within study sites (Table 1, Figs 1A,B, S1).

**Fig 1.**
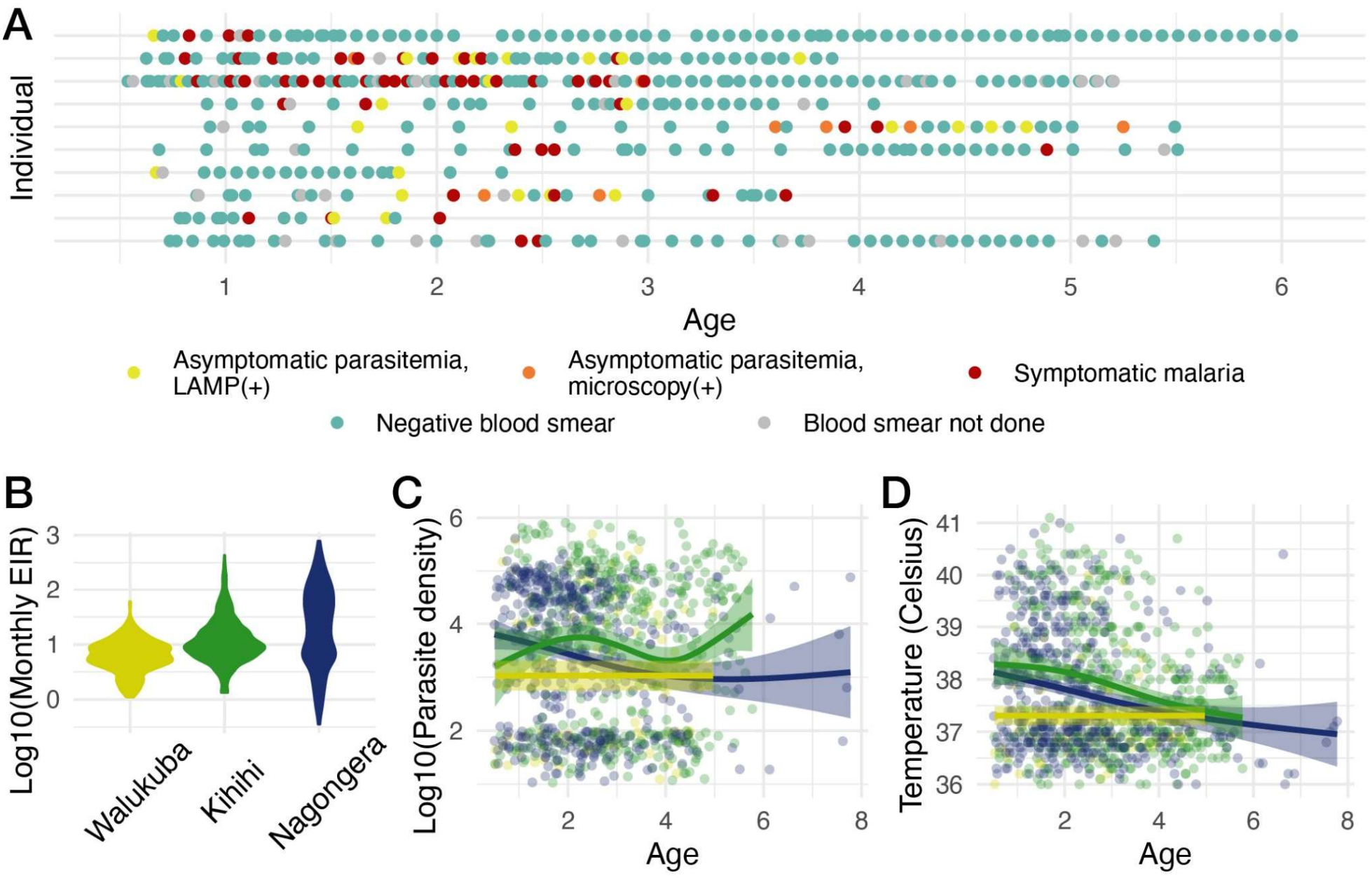
Evidence of anti-parasite and anti-disease immunity developing across transmission intensities in the birth cohort. (A) Random sample of 10 individual trajectories in the birth cohort showing study visits colored by *Pf* testing. (B) Distribution of participants’ entomologic inoculation rate (EIR) in infectious bites per person per year estimated monthly from household mosquito light trapping, stratified by study site. Given *P. falciparum* infection, parasites/μL measured on a log10 scale (C) and body temperature at the time of the visit measured in Celsius (D) plotted against age colored by study site. Lines with shaded 95% confidence intervals show the relationships estimated by generalized additive models.

**Table 1.**
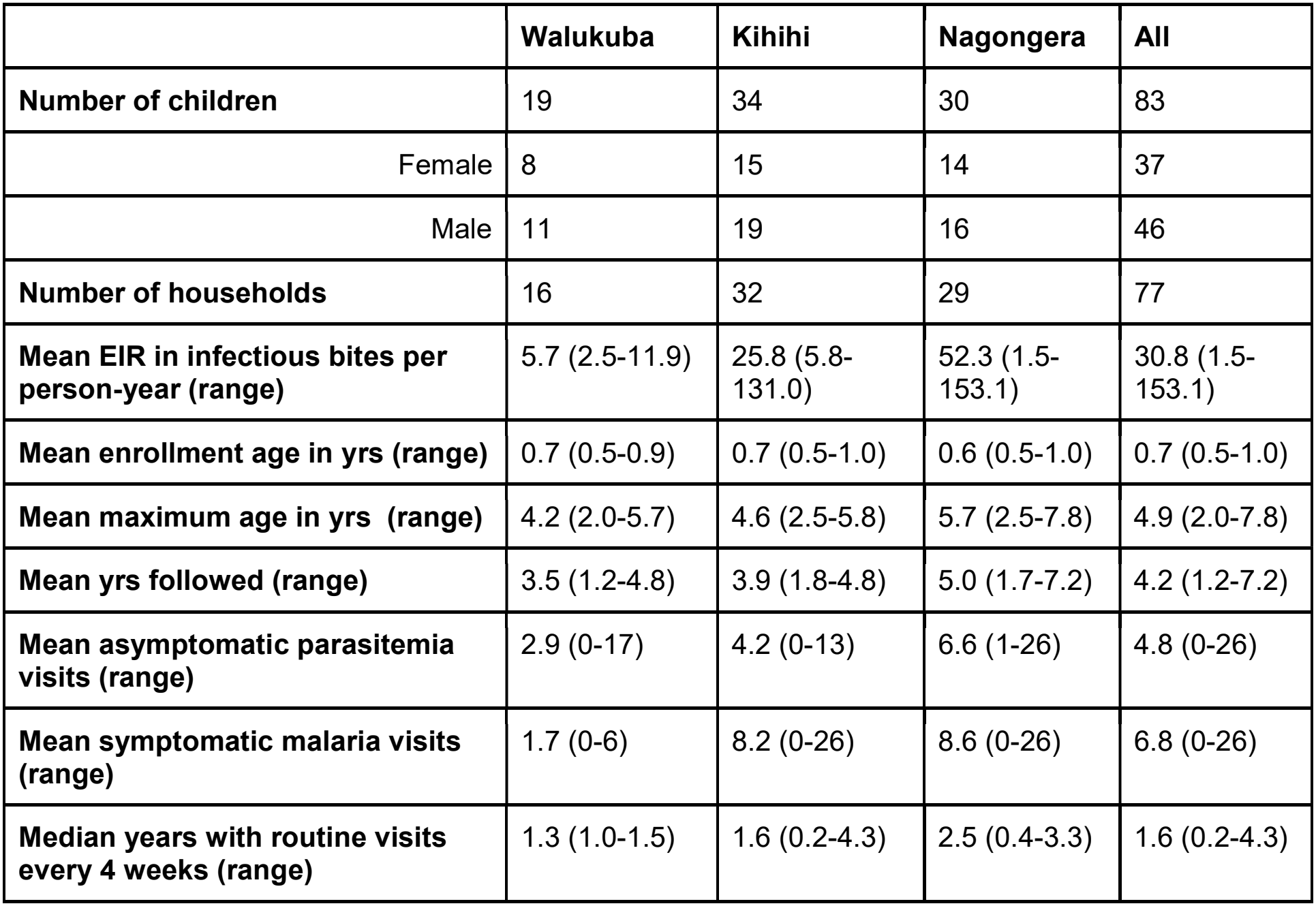
Characteristics of birth cohort stratified by study site.

|  | **Walukuba** | **Kihihi** | **Nagongera** | **All** |
|---|---|---|---|---|
| **Number of children** | 19 | 34 | 30 | 83 |
| Female | 8 | 15 | 14 | 37 |
| Male | 11 | 19 | 16 | 46 |
| **Number of households** | 16 | 32 | 29 | 77 |
| **Mean EIR in infectious bites per person-year (range)** | 5.7 (2.5-11.9) | 25.8 (5.8-131.0) | 52.3 (1.5-153.1) | 30.8 (1.5-153.1) |
| **Mean enrollment age in yrs (range)** | 0.7 (0.5-0.9) | 0.7 (0.5-1.0) | 0.6 (0.5-1.0) | 0.7 (0.5-1.0) |
| **Mean maximum age in yrs (range)** | 4.2 (2.0-5.7) | 4.6 (2.5-5.8) | 5.7 (2.5-7.8) | 4.9 (2.0-7.8) |
| **Mean yrs followed (range)** | 3.5 (1.2-4.8) | 3.9 (1.8-4.8) | 5.0 (1.7-7.2) | 4.2 (1.2-7.2) |
| **Mean asymptomatic parasitemia visits (range)** | 2.9 (0-17) | 4.2 (0-13) | 6.6 (1-26) | 4.8 (0-26) |
| **Mean symptomatic malaria visits (range)** | 1.7 (0-6) | 8.2 (0-26) | 8.6 (0-26) | 6.8 (0-26) |
| **Median years with routine visits every 4 weeks (range)** | 1.3 (1.0-1.5) | 1.6 (0.2-4.3) | 2.5 (0.4-3.3) | 1.6 (0.2-4.3) |

Children were followed in the study for an average of 4.2 years. During that time, children showed modest evidence of malaria immunity developing in correlation with transmission intensity. In Nagongera, which had the highest transmission intensity, children developed evidence of anti-parasite immunity, defined as decreasing parasite densities with age upon *P. falciparum* infection (Fig 1C). In all but the lowest transmission intensity site (Walukuba), children developed evidence of anti-disease immunity, defined as decreasing temperature with increasing age for parasite(+) timepoints (Fig 1D). These results were consistent with previous work demonstrating development of malaria immunity with increasing age and transmission intensity ^47,51,52,54^. We hypothesized this effect was mediated by both increasing cumulative infection number and increasing exposure to specific variants of relevant polymorphic antigens. Therefore, we employed longitudinal sequencing of *AMA1* from *P. falciparum*-infected blood samples to infer unique infections and to estimate the independent effect of repeated infection versus antigen-specific protection at the C1L epitope, a locus in *AMA1* previously associated with antigen-specific immunity ^36^.

We successfully sequenced and called *AMA1* haplotypes in replicate from 82 individuals across 765 parasite(+) study visits (Fig S2), for an average of 9.3 parasite(+) visits per person, or 83% of an individual’s parasite(+) visits during the study period (Fig S3). Sequencing underwent extensive quality control to avoid miscalling by contamination or PCR error (see methods) and was more successful in samples with higher parasite density, resulting in slight enrichment of successful genotyping for symptomatic vs. asymptomatic visits. We identified 62 unique *AMA1* haplotypes in our cohort (expected heterozygosity of 0.95, Table S1), with each sample containing a median of two haplotypes (range: 1-18). New infections were inferred as the presence of any haplotype(s) not observed in the previous sequenced sample. For our primary analysis, haplotypes were simulated for parasite(+) visits with missing sequencing, which may bias toward overestimating infections. However, supplemental analyses were checked for sensitivity to this assumption by omitting visits if missing sequencing, which may bias toward underestimating infections.

After inferring infections, we characterized the correlation between infection number and measurements of immunity. We found no correlation between number of prior infections and initial parasite density of an infection (Pearson’s Correlation: 0.011, *p*=0.76) or between number of prior infections containing C1L haplotype(s) present in the current infection and initial, total parasite density (Pearson’s Correlation: -0.011, *p*=0.74) (Figs 2A,B). We found a weak, negative correlation between number of infections and temperature (Pearson’s Correlation: - 0.096, *p*=0.006) and between number of homologous C1L haplotype exposures and temperature (Pearson’s Correlation: -0.071, *p*=0.04) (Fig S4). We hypothesized these absent or weak relationships might result from not accounting for variance between individuals or choosing the wrong metric of exposure. Therefore, we tested more broadly for anti-parasite and anti-disease immunity developing with increasing general or antigen-specific exposure by constructing univariate, mixed effect models with random effects for individuals predicting parasite density and temperature from multiple sequencing-derived metrics of overall parasite exposure and C1L-specific exposure.

**Fig 2.**
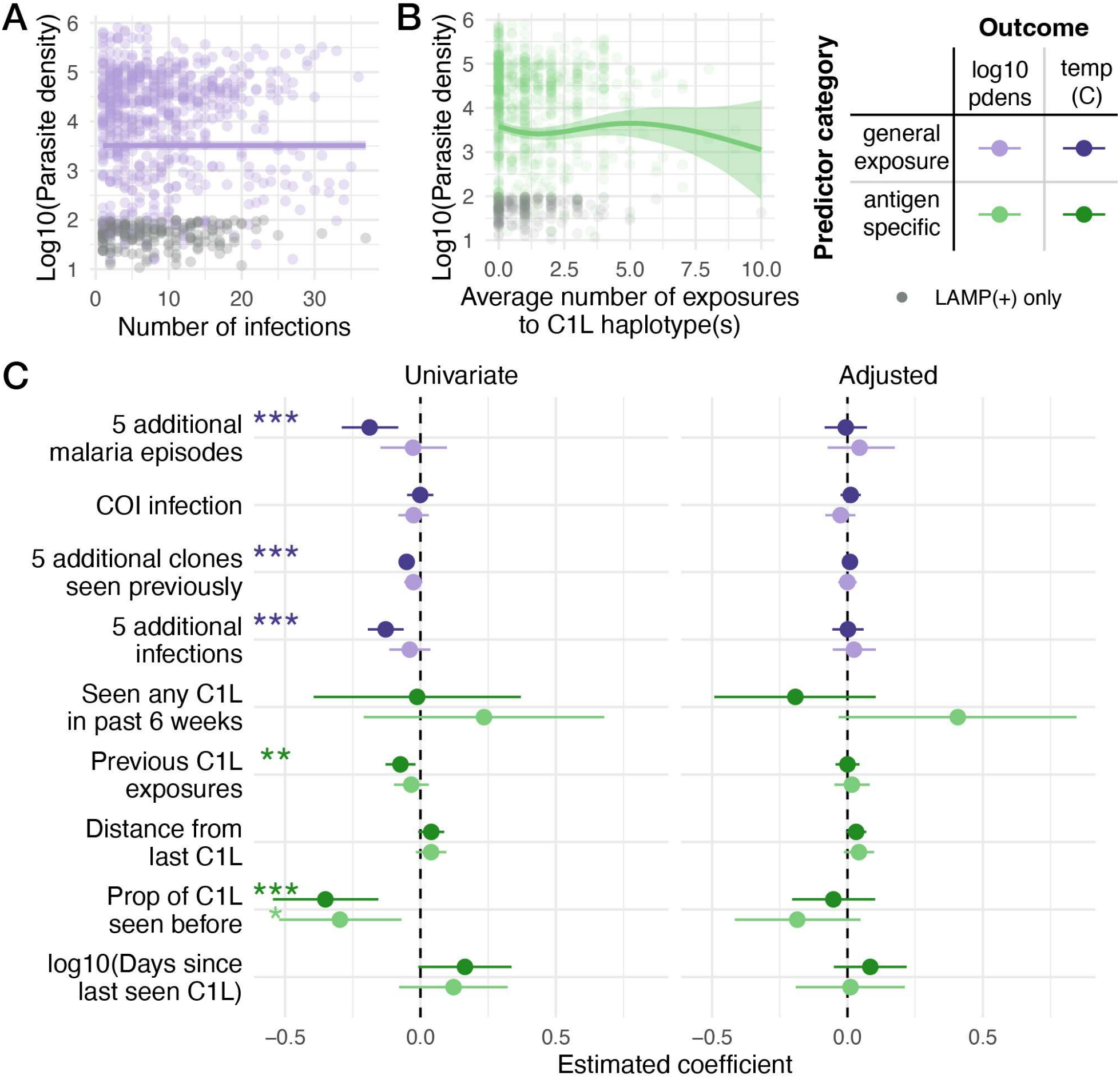
Infection outcomes are unaltered by sequence-derived metrics of general or C1L-specific increasing exposure. Parasite density is not altered with increasing (A) infection number or (B) previous exposures to the C1L haplotype(s) in the current infection. Lines with shaded 95% confidence intervals show relationships estimated by general additive models. Samples which were LAMP (+) only, for whom parasite densities were simulated, are shown in gray. (C) Estimated coefficients from linear mixed effect models of infection outcomes with random effects for individuals for sequence-derived metrics of general (purple) or antigen-specific exposure (green). Lighter shades show coefficients for outcome of parasite density (in log10 parasites/*μL*) while darker shades show coefficients for temperature (℃). Univariate models only estimate fixed effects for the variable. Adjusted models of parasite density include fixed effects for the variable, log10(monthly EIR), log10(days since last parasite(+) visit), and sickle cell trait/disease. Adjusted models of temperature estimate fixed effects for the variable, log10(parasites/μL), age, and sickle cell trait/disease. Coefficients significantly different from zero at are denoted by: *= 95% CI, **= 99% CI, and ***= 99.9% CI.

In univariate models, none of the sequencing-derived metrics of general exposure – number of clones in current infection, cumulative number of prior infections, and number of clones infected with previously – were significant predictors of parasite density (Fig 2C). However, the latter two were significant predictors of temperature, with every 5 additional infections associated with a reduction in temperature of 0.13 ℃ (95% CI: -0.19, -0.06) and exposure to 5 additional clones associated with a reduction in temperature of 0.05 ℃ (95% CI: -0.08, -0.02). In univariate models, prior exposure to all C1L haplotype(s) present in the current infection was associated with a 50% (95% CI: 15-70%) reduction in parasite density, but no other metrics of C1L exposure were significant predictors of parasite density. Previous exposure to all C1L haplotype(s) in the current infection was also associated with a reduction in temperature of 0.35 ℃ (95% CI: -0.54, -0.16), and each repeat exposure to a C1L haplotype was associated with a reduction in temperature of 0.07 ℃ (95% CI: -0.12, -0.02) in univariate models.

Sickle cell trait/disease, recency of prior infection, and measures of general *P. falciparum* exposure, not derived from sequencing, such as number of malaria episodes, age, and the monthly household entomologic inoculation rate, were also predictive of parasite density and/or temperature given infection in univariate models (Fig S5). To test if sequence-derived metrics of general exposure or C1L exposure remained significant after adjusting for other sources of variation in parasite density and temperature, we estimated their coefficients in multivariate, mixed effect models, with covariates chosen to minimize model error (Fig 2C). We adjusted models of parasite density for days since the last parasite(+) visit, the monthly household entomologic inoculation rate, and sickle cell trait/disease; models of temperature were adjusted for parasite density, age, and sickle cell trait/disease (Fig S6). After adjustment for these variables, none of the sequence-derived metrics of general or C1L-specific exposure remained significantly associated with parasite density or temperature (Fig 2C). These results were largely robust to imperfect detection of *AMA1* haplotypes and to omitting timepoints with missing genotyping (Fig S7). When omitting timepoints with missing genotyping, the distance in amino acids of the current C1L haplotype became a marginally significant predictor for both parasite density and temperature, but the estimated coefficients remained small and similar in magnitude to results when simulating missing sequencing.

These results appeared incongruent with our hypothesis and with previously published results suggesting that increasing cumulative exposure was the primary mediator of malaria immunity, whether strain-specific and/or strain-transcendent ^47,51,52,54^. Instead, putatively more direct measures of exposure, like number of infections, were insignificant while putatively indirect measures of exposure, such as monthly EIR and age, remained predictive of infection outcomes. The lack of signal at the C1L epitope also contradicted previous work, which has found a reduced risk of symptomatic malaria when re-infected by a homologous C1L haplotype, though effects did wane ^36,37^. Therefore, we built a simulation model of blood-stage *P. falciparum* infections to understand if and how these results might be consistent with existing literature.

### Design and validation of within-host model

Parasite antigenic diversity, with respect to the number of antigens presented during the parasite life cycle and in the genetic diversity of those antigens, is hypothesized to contribute to the slow development of immunity to malaria. However, few models of *P. falciparum* infection explicitly model parasite diversity at multiple loci ^64–68^. Existing models largely focus on antigenic diversity during a single infection, rather than across multiple infections. To incorporate the impact of antigenic diversity on infection dynamics across time, we developed a multi-locus, multi-allele model of blood-stage *P. falciparum* and used it to simulate parasite densities and malaria episodes longitudinally in individuals from 0-8 years.

Figure 3 provides an overview of model design (A) and fitting (B), and the Appendix describes both in detail. In brief, each parasite inoculation contains a random combination of alleles across multiple loci drawn from population allele frequencies. Upon infection, individuals develop allele-specific immunity, which decays upon infection clearance. Parasites grow logistically, and growth rates are modified by the sum of allelic immunity to that parasite. When parasite densities reach a previously estimated fever threshold that increases with age and transmission intensity, symptomatic malaria occurs and is successfully treated ^47^. We modeled individuals across a range of EIRs (10-250 bites/person/year), number of antigenic loci (2-100), alleles per locus (2-40), allele frequency skews, and immunity half-lives (100-1000 days) using Latin hypercube sampling across 500,000 simulations to identify the parameter space that captured empirically observed trends: cases and parasite density decreased with age, with occasional, residual symptomatic malaria in some 8-year old cohort members ^47,62,63^. Models incorporating individual and locus variability in acquisition of immunity were most consistent with our empiric data and existing literature, recapitulating previously identified trends of anti-disease and anti-parasite immunity developing faster with increasing transmission intensity (Figs 4, S8) ^47,52,62,63,69–73^. Thus, we utilized this framework to infer the underlying data generating process that may have led to our empiric observations.

**Fig 3.**
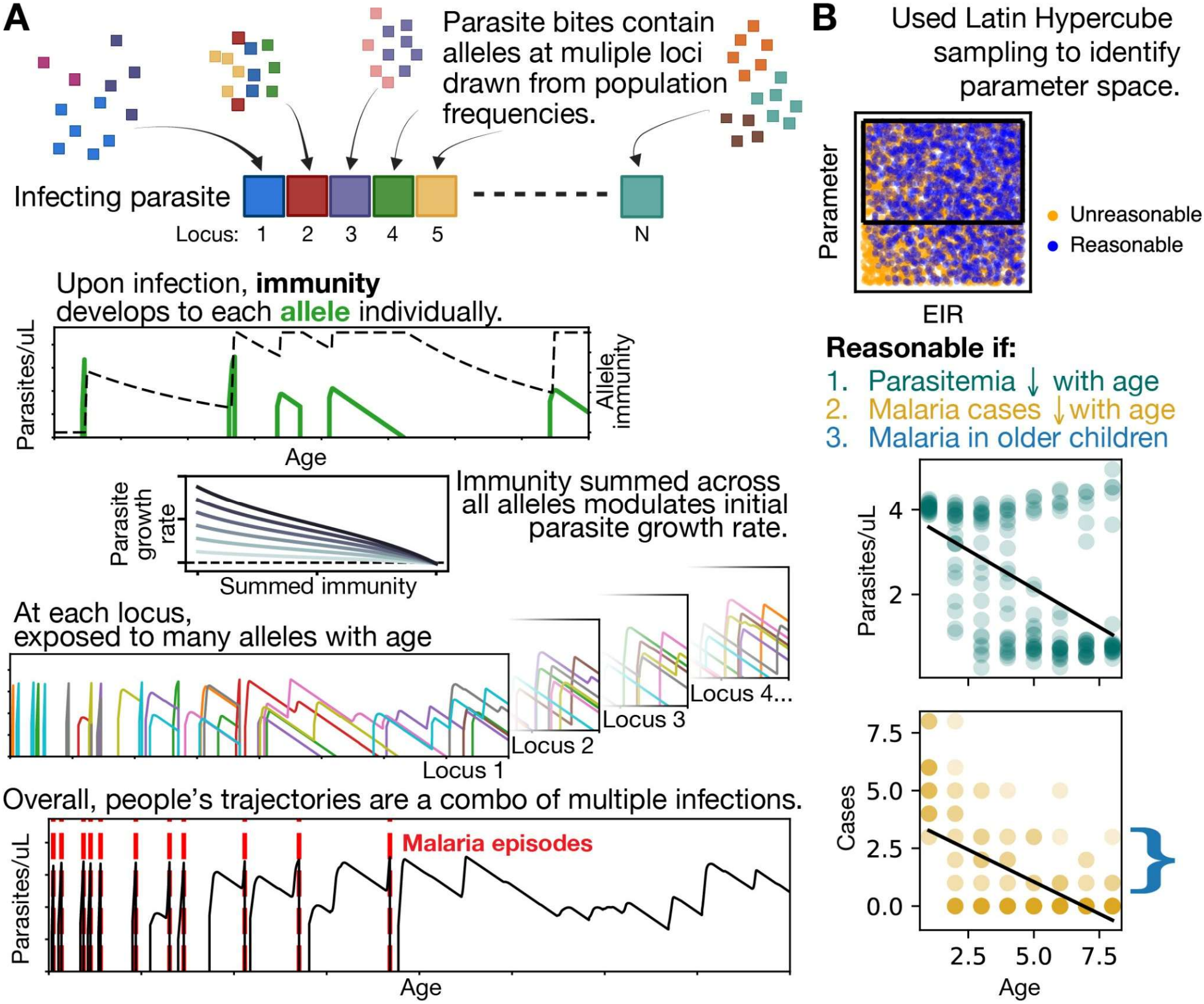
Design and fitting of the multi-locus, multi-allele, longitudinal model of *P. falciparum* infections. (A) shows the design of a longitudinal model of *P. falciparum* tracking allele-specific parasite densities and immunity, total parasite densities, and symptomatic malaria episodes from ages 0-8 years. Parasite density is shown on the log scale (B) shows the general approach to identify a reasonable parameter space for the model.

**Fig 4.**
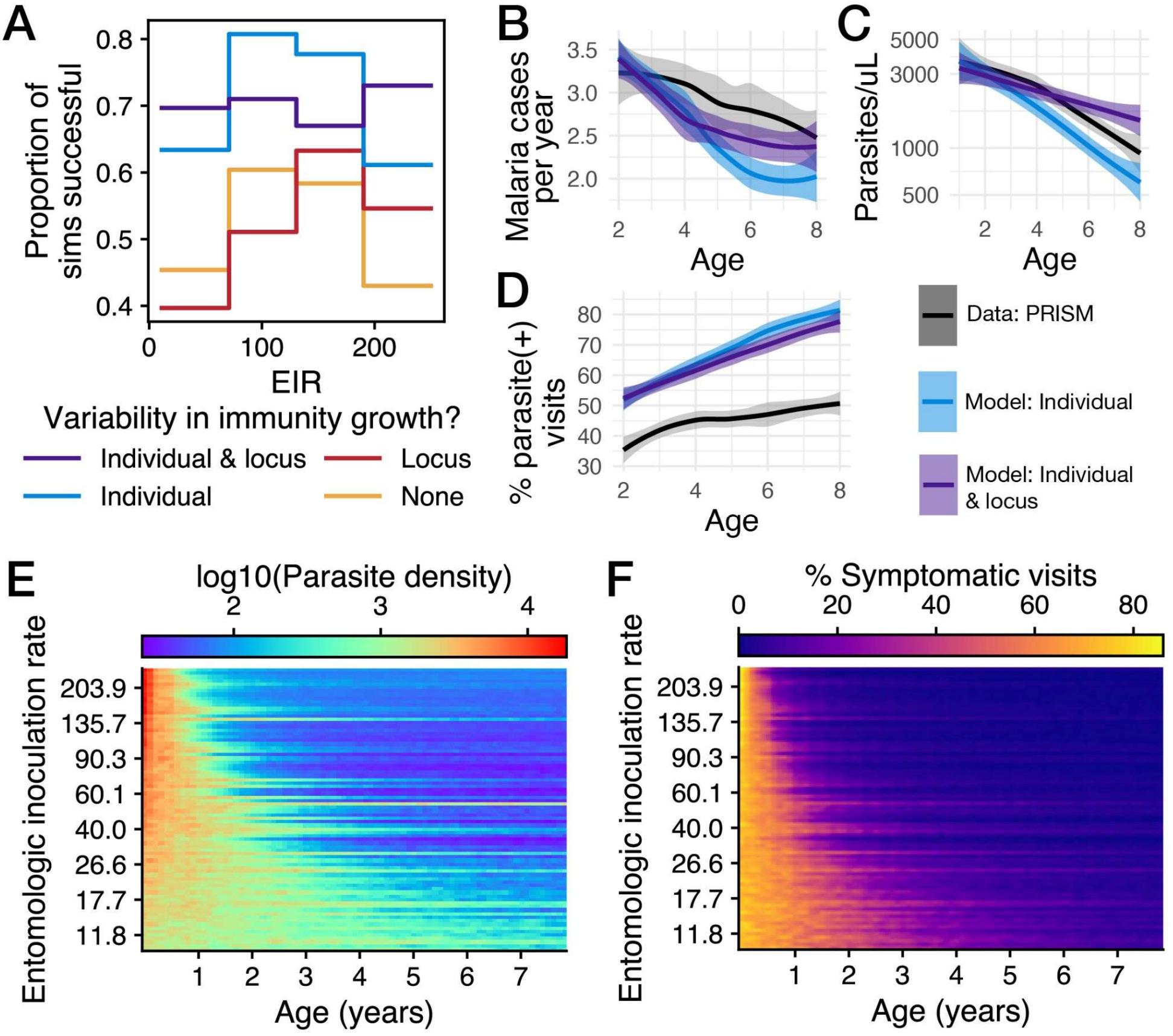
With individual variability in immunity development, models recapitulate anti-parasite and anti-disease immunity. (A) shows the proportion of simulations successful in the final, trimmed parameter space for models with variability in immunity growth rates: yellow = no variability, red = variability across loci, blue = variability across individuals, and purple = variability across individuals and loci. Infection and disease trends by age from a single simulated cohort are shown in (B)-(D) for individual (blue) and individual and locus (purple) immunity models relative to cross-sectional data from the PRISM cohort (black). Heatmaps show parasite density given infection (D) and percent of symptomatic parasite(+) study visits (F) by age (x-axis) and EIR (y-axis) in cohorts simulated using individual and locus variability in immunity growth rate. EIRs range from 10-250 plotted on a log10 scale.

### Best practices for inferring infections from parasite genetic data

Having developed a model replicating broad anti-parasite and anti-disease immunity trends, we used it to simulate cohort-like datasets that mirrored the study design of our observed data. We then used these simulated datasets to understand why increasing immunity was not associated with increasing infection number in our cohort study. We found that the total estimated infections from the simulated data did not correlate with the number of simulated infections (Pearson’s *R:* - 0.10) (Fig 5A). Instead, estimated infections correlated with symptomatic malaria episodes (Pearson’s *R*: 0.94) (Fig 5B), suggesting many asymptomatic infections were missed. While estimated and true infection numbers were correlated per individual (Fig 5C), individual variability in rates of infection and proportion of infections detected as immunity develops obfuscated the relationship at a population level. Indeed, we observed a negative, median correlation between true and estimated infections for many simulations. Though seemingly paradoxical, this could be explained by individuals who develop immunity faster having a larger proportion of asymptomatic, undetected infections and receiving less treatment.^74–76^

**Fig 5.**
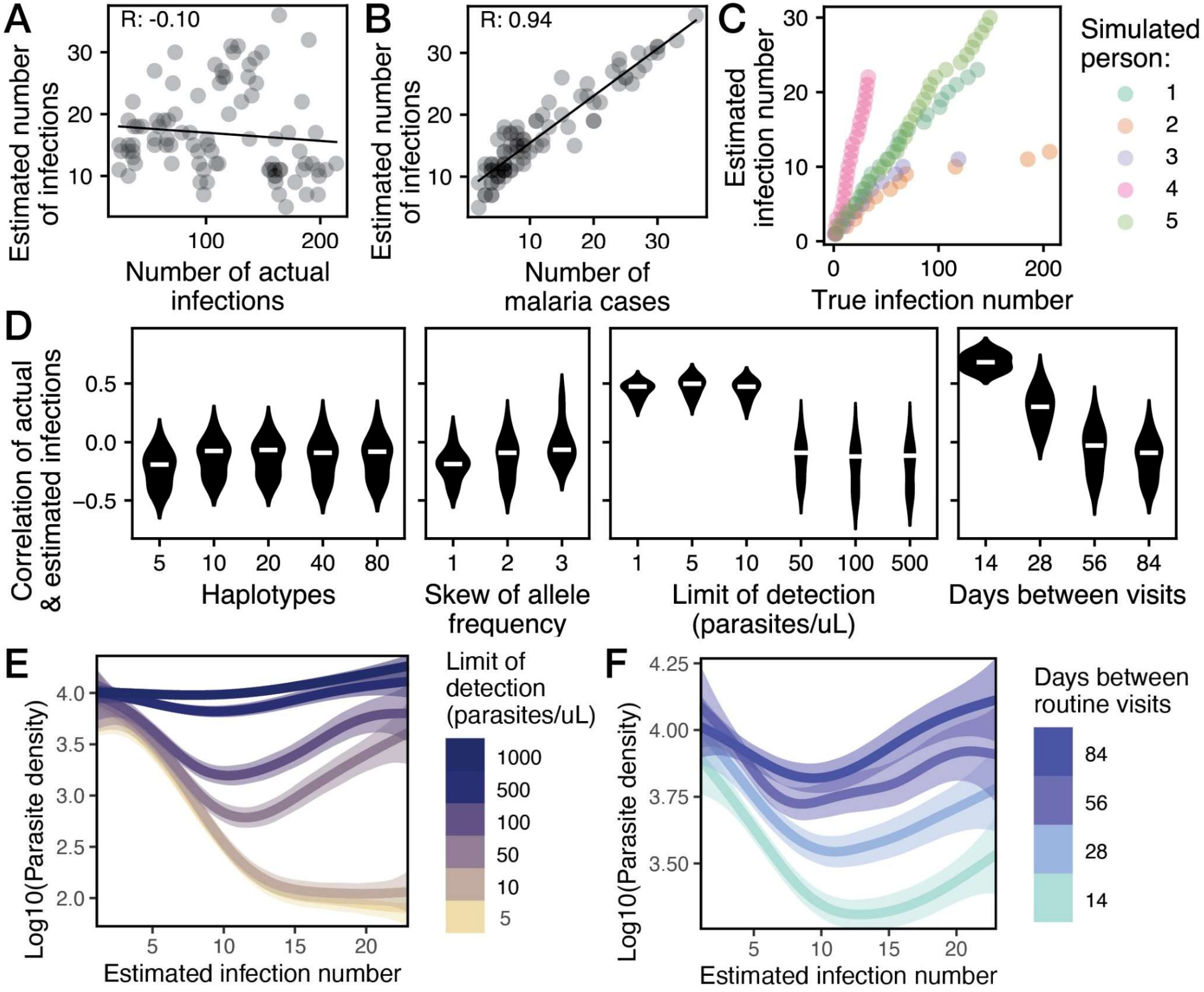
Estimated infections only correlate with actual infections and exposure dynamics with a low limit of detection and/or frequent visits. We simulated AMA1 sequence data and inferred infections using a routine visit frequency=84 days, sequencing limit of detection (LOD)=50 parasites/μL, minimum haplotype frequency=0.5%, haplotypes at sequenced locus=40, number of sequenced loci=1, and allele frequency skew = 2. For each individual, (A) shows the correlation between estimated total infections and actual total infections while (B) shows the correlation between estimated total infections and symptomatic malaria cases. (C) shows the relationship between estimated infection and actual infection number for each infection colored by the simulated person. (D) displays the distribution of correlation coefficients between actual and estimated infections for 10 simulated cohorts (n=90 people per cohort) with marginal changes in numbers of haplotypes, allele skew frequency, sequencing limits of detection, or frequency of visits. General additive models show the relationship between estimated infection number and parasite density at varying LODs (visit frequency = 84 days) (E) and visit frequencies (LOD=500 parasites/μL) (F).

To evaluate how the correlation between estimated and actual infections could be improved, we simulated correlations across a range of study design parameters, comparing the marginal change with each variable. Altering minimum haplotype frequencies, sequencing additional loci, or increasing allelic diversity beyond 20 haplotypes did not lead to increases in correlation; increasing allele frequency skew resulted in a minor improvement in correlation between actual and observed infections (Fig 5D, S9). Two factors related to study design, or observation process, did result in a major improvement in the correlation between estimated and actual infections: (1) decreasing the limit of parasite detection and (2) increasing the frequency of routine visits. Decreasing the limit of detection from ≥50 to ≤10 parasites/μL increased correlation between estimated and actual infections from a median Pearson’s *R* of -0.1 to 0.5 (Fig 5D). This threshold effect likely corresponds to successfully sequencing haplotypes at parasite densities typically reached during asymptomatic infections in young children.

Independently, infection correlations increased with a higher frequency of routine visits, going from a median Pearson’s R of -0.09 with 3-month visits to 0.30 with monthly visits and 0.68 for every 2 weeks (Fig 5D). These marginal trends persist across bivariate relationships between study design variables (Fig S10).

Specific study design conditions, including insensitive sequencing assays or infrequent sampling, were able to reproduce the flat relationship between parasite density and infection number observed in the birth cohort dataset (Figs 2A, 5E,F). Lowering the limit of sequencing detection allowed recovery of the expected negative correlation between parasite density and infection number. Similarly, with increasing visit frequency, simulations were able to recover the expected negative relationship between parasite density and infection number, though not to the same degree as by decreasing limit of detection (Fig 5F). The paradoxically positive, weak relationship between parasite density and infection number observed with infrequent study visits (≥ 84 days) or an insensitive sequencing assay (1000 parasites/*μL*) likely resulted from the increasing fever threshold that develops with immunity. At these cutoffs, sequenced infections primarily compose symptomatic, malaria episodes.

These simulated results suggest that our inability to detect a relationship between inferred infections and infection outcomes in the birth cohort may have stemmed from an inability to accurately detect infections, rather than a true absence of a relationship between exposure and immunity. To further confirm the hypothesis that we were missing infections in birth cohort data, we reanalyzed a subset of the cohort-person-time where monthly visits occurred by downsampling to every 3 months. We found that one third of infections detected with monthly sampling were missed when sampling every three months, consistent with the estimated proportion of missed infections in simulated data (Mann Whitney U: *p*=0.59) (Fig S11).

Given this conclusion, we used simulations to determine how much variance in infection correlation was attributable to each study design variable (Table 2), i.e. what alterations in study design will have the largest impact on accurate infection inference? When considering variables individually, sequencing limit of detection explained 59% of the variance in correlation between inferred and actual infections while routine visit frequency explained 9% of variance. When accounting for all study design variables, variance attributable to sequencing limit of detection further increased to 67% for sequencing limit of detection and 24% for weeks between visits.

**Table 2.** Results from GLM of correlation between true and estimated infections.

| **Predictor variable** | **Coefficient (95% CI)** | **Univariate *R<sup>2</sup>*** | **Partial *R<sup>2</sup>*** |
|---|---|---|---|
| **Weeks between visits** | -0.035 (-0.036,-0.034) | 0.09 | 0.24 |
| **Log10(Haplotype detection freq)** | 0.008 (0.002,0.014) | 0.00 | 0.00 |
| **Log10(Limit of detection)** | -0.387 (-0.390,-0.385) | 0.59 | 0.67 |
| **Number of sequenced loci** | 0.014 (0.012,0.015) | 0.00 | 0.00 |
| **Log2(Number of haplotypes at locus)** | 0.040 (0.038,0.041) | 0.02 | 0.05 |
| **Skew in allele frequency** | 0.061 (0.058,0.064) | 0.01 | 0.04 |

Overall, our results suggest that future research using *P. falciparum* sequencing to infer infections and recover exposure dynamics should first focus on maximizing the sequencing limit of detection and next on increasing the frequency of active sampling. Sequencing loci with many haplotypes and a skewed allele frequency may also contribute to accurate infection inference, though only to a small degree.

## Discussion

In this study, we show that when using longitudinal cohorts to study the development of immunity to malaria, key features of study design strongly influence whether the data are sufficient to reconstruct infection histories and assess associations with immunity. When we profiled *AMA1* haplotypes in longitudinal blood samples from a near-birth cohort in Uganda and used sequence data to infer incident infections, we found limited evidence of anti-parasite or anti-disease immunity developing with increasing, sequence-derived infection numbers or variant-specific exposure to AMA1 haplotypes.

Using a longitudinal, multi-locus, multi-allele model of blood-stage *P. falciparum* infection dynamics, we found that under study conditions similar to our birth cohort data, too many infections were unobserved. As a result, sequencing-derived infection histories did not capture the cumulative exposure necessary to investigate the association between decreasing parasite density with increasing infection number. Importantly, however, simulations suggested relationships between true infections, estimated infections, and evidence of clinical immunity (such as decreasing parasite density) could be recovered with either a lower sequencing limit of detection and/or an increase in routine visit frequency.

A body of prior work has used *P. falciparum* sequencing to longitudinally track infections, yet has not clearly quantified what fraction of total infections are observed ^33–39^. Our study builds upon this research by estimating the number of missing infections and identifying key study design features necessary to reconstruct accurate infection histories. We find that sequencing assay sensitivity has the greatest impact on infection inference; however, frequent, active sampling can compensate when sequencing sensitivity is constrained. These results help explain why studies with more frequent sampling, *i.e.,* monthly, have detected exposure-immunity relationships not observed in our dataset, which relied on 3-month sampling for the majority of follow-up ^37^. Consistent with current practice, sequencing highly diverse loci with allele frequencies reflecting selection pressure also improves infection inference. Yet we observed little benefit from sequencing additional loci once diversity exceeds ∼20 haplotypes, consistent with prior work ^59^. Together, these findings argue that given a sufficiently high sequencing sensitivity and/or frequent enough sampling, sequencing of a single, highly diverse gene may be sufficient to quantify infection history.

In addition to the study design challenges revealed by simulations, inadequate length of follow-up may have further limited our analysis of the cohort data ^47,77^. Individuals were followed for an average of 4 years, until age 5. Children may not have developed significant enough anti-parasite or anti-disease immunity during this time period to identify associations with general or antigen-specific exposure, especially in the lowest transmission intensity site. Additionally, the latter study years coincided with a reduction in *P. falciparum* transmission intensity due to insecticide residual spraying in the region, so infection burden for participants with longer follow-up times was significantly lower than earlier years ^78,79^. While outside the scope of our modelling work given the incomplete understanding of immunity development, length of follow-up time required to identify an effect of anti-parasite or anti-disease immunity remains an important, open question for future studies of naturally acquired immunity to malaria.

While malaria modelling necessarily involves simplifying assumptions, several of our results are reassuring that our conclusions are not driven by model misspecification ^64^. First, incorporating individual heterogeneity in immunity acquisition was required to reproduce well-established epidemiologic patterns, including age-dependent declines in parasite density and disease, across a range of transmission intensities ^47,52,54^. Notably, this heterogeneity led to differing infection detection rates across individuals, thus contributing to inference error and reflects known biologic variability from host genetics, co-infections, and environmental factors ^73,80–84^.

Thus, this model component likely captures a real source of bias as opposed to introducing an artificial one. It further adds value to existing literature by demonstrating that individual heterogeneity needs to be included in malaria models aimed at recapitulating infection dynamics within humans ^85,86^.

Second, while the model overestimated the number of asymptomatic parasite(+) visits compared to the PRISM cohort, this overestimation may largely reflect persistent infections. We chose not to explicitly model fine-scale within-host dynamics, such as the 48-hour parasite life cycle, nor do we include multi-copy antigen families (e.g. *var* genes), whose expression switching prolongs infection duration ^64,87,88^. Thus, in the model, there are not cyclic, parasite density troughs during which an infection could be undetectable that may be present in real-world infections ^87,89–91^. More broadly, the model was designed to capture general features of infection and immunity dynamics rather than to reproduce exact empirical values. Thus, while the specific parameter values, such as sequencing limit of detection or visit frequency, may vary from simulations to real-world settings, the qualitative conclusion that accurate inference critically depends on detecting low-density infections likely remains robust.

In conclusion, our empiric and simulation results emphasize that the ability to accurately infer infection histories from sequence data is fundamentally constrained by important choices in study design. Prioritizing highly sensitive sequencing assays and frequent, active sampling are essential to accurately infer unique infections and correspondingly resolve parasite dynamics, including disentangling their impact on malaria immunity.

## Materials and Methods

### Data and code availability

Visit and entomological data for the PRISM Cohort has been previously published at ClinEpiDB: https://clinepidb.org/ce/app/workspace/analyses/DS_0ad509829e/new/details. Visit and entomological data for the PRISM2 Cohort has been previously published at ClinEpiDB: https://clinepidb.org/ce/app/workspace/analyses/DS_51b40fe2e2/new/details. Allele calls from sequence data and the code used to analyze sequence & metadata for PRISM birth cohort is at: https://github.com/cassiawag/s3timulate-ama1. Within-host model code is available at: https://github.com/cassiawag/pf-WithinHost-Model. Code was written in Python 3.11.0 and R 4.5.0

### Sample collection and study design

We used longitudinal visit data, entomological surveys, and blood samples from a subcohort of 83 children in the Program for Resistance, Immunology, Surveillance and Modeling of Malaria in Uganda (PRISM) study who were under 1 year of age at time of enrollment in the study, followed until at least 2 years of age, and had 2+ *P. falciparum* incident infections, defined as either a routine, parasite(+) study visit or a non-routine afebrile, parasite(+) study visit that was not within 7 days of a malaria episode ^63^. Sixteen children in the PRISM study were subsequently enrolled in the consecutive PRISM2 study, and we included any additional data for these individuals ^92^. Overall, our subcohort included data from August 2011 - October 2019.

The PRISM study has been described elsewhere, but briefly, it was an observational, longitudinal, household cohort study from 2011-2018 run in three different sub-counties of Uganda – Walukuba in Jinja District, Kihihi in Kanungu District, and Nagongera in Tororo District – with varying transmission intensities (annual entomologic inoculation rates (EIRs) ranging from: 2-300) ^47,62,63,93^. Households with a child between 0.5-10 years of age were randomly selected and invited to participate. Cohorts were dynamic, so additional children in enrolled households were invited to participate as they became eligible. Unless participants were withdrawn from the study, voluntarily or due to failure to comply with study visits, children were followed until the study’s end or reaching age 11. The study included active (routine evaluation every 1-3 mos) and passive follow-up (evaluation upon illness). Routine visits occurred every 3 months for the initial study period and then shifted to every 4 weeks in late 2014. Since participants in Nagongera were followed into the PRISM2 study, children from Nagongera had more study years with routine visits every 4 weeks (see Table 1). At routine visits, children were tested for asymptomatic parasitemia using thick blood smears, evaluated by two experienced microscopists. At sick visits, children with a reported fever in the past 24 hours or with a tympanic temperature > 38.0°C were tested for malaria using a thick blood smear. Patients with positive smears were diagnosed with symptomatic malaria and treated with artemether-lumefantrine, the recommended first-line treatment in Uganda at the time. Complicated or recurrent malaria within 14 days of therapy was treated with quinine. Dried blood spots collected from all visits were later tested for asymptomatic parasitemia using a previously described LAMP assay, with a sensitivity of detection around 1 parasite/μL ^94^. Additionally, mosquito surveys were conducted every month at all study households using miniature CDC Light traps (Model 512; John W. Hock Company). Female anopheles mosquitoes were tested for sporozoites using an ELISA technique, allowing for calculation of EIRs across time ^93^.

Individuals were genotyped for four polymorphisms associated with altered malaria risk: sickle hemoglobin, ɑ-thalassemia due to 3.7 kb deletion, G6PD deficiency, and CD36 T118G heterozygosity as previously described ^95^.

The subsequent PRISM2 study has also been described elsewhere ^34,79,92^. Study format was similar to the original PRISM study, except it only enrolled 80 households from the Nagongera sub-county in Tororo County; individuals were not genotyped for polymorphisms associated with altered malaria risk; routine visits were every 28 days, and qPCR rather than LAMP was used to detect sub-microscopic, asymptomatic parasitemia. The study ran from October 2017-October 2019.

### EIR calculation

EIRs were calculated for each month for each household using a three-month sliding window using the below equation:

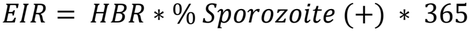

*HBR*, or household biting rate, was defined as the geometric mean of the number of mosquitoes caught in light traps in that household during that time window. Given low levels of percent sporozoite positivity detected, the percent sporozoite positive was calculated from all mosquitoes tested in a study site during the time window.

### DNA extraction and AMA1 sequencing

We performed amplicon sequencing of *apical membrane antigen 1 (AMA1)* on dried blood spots (DBS) or cryopreserved whole blood (WB) for all available samples from a parasite(+) visit, a total of 1065 samples from 885 parasite(+) study visits. DNA was extracted from DBS samples using Tween-Chelex extraction as described elsewhere ^96^. DNA was extracted from WB samples using QIAamp DNA Mini Kit (Qiagen, CA, USA) following the manufacturer’s recommendations. Extracted DNA was transferred to a 96-well plate and stored at −20 °C until processing. Parasite densities were confirmed using *var*ATS ultra-sensitive qPCR as described previously ^97^. Hemi-nested PCR was used to amplify a 236 base-pair segment of *AMA1* ^34,98^.

Samples were stratified into three parasite density categories for amplification. Within each category, samples were randomly assigned to plates, amplified in duplicate, indexed with custom, combinatorial 12 base-pair dual indexes (TruSeq), pooled, and purified by bead cleaning. For the second amplification step of the hemi-nested PCR, samples with a *varATS* qPCR < 10 parasites/μL were amplified for 25 cycles; samples with a *varATS* qPCR ≥ 10 parasites/μL and < 10,000 parasites/μL were amplified for 20 cycles; samples with a *varATS* qPCR ≥ 10,000 parasites/μL were amplified for 10 cycles. 150 base pair, paired-end sequencing was performed on Illumina NextSeq or NovaSeq.

### Haplotype calling and quality control

Data extraction, processing, and haplotype clustering were performed using SeekDeep ^99^, with designation of duplicate samples to validate haplotype calls, as previously described ^34^. Called *AMA1* haplotypes underwent additional quality control to detect signals of contamination. PCR plates with haplotype calls in negative control (water) samples were excluded from the analysis and re-sequenced. For each sequencing experiment, the distribution of shared haplotypes in samples adjacent on a plate was compared to the distribution of shared haplotypes in samples across all plates. Plates with an elevated number of haplotypes in adjacent samples were excluded from the analysis (Fig. S2A). A minimum read depth of 10 and a minimum frequency cutoff of 0.5% in both replicates was required for all haplotypes. This frequency cutoff was determined because 97.8% of haplotypes in samples with ≥ 100 parasites/μL met this cutoff (Fig. S2C), and sequencing quality dropped off in samples below 100 parasites/μL (Fig. S2B). After quality control, we observed a high correlation (Pearson’s R: 0.98) between haplotype frequencies in replicate samples (Fig S2D).

Parasite(+) visits with multiple samples were deduplicated, so *AMA1* calls from only a single sample were included in the analysis. A subset of data (58/134) from parasite(+) visits that did not show haplotype frequency concordance between samples were removed. For parasite(+) visits with WB and DBS samples successfully sequenced, data from WB samples was kept. For the remaining multiple samples, data from the sample with the highest *varATS* qPCR value was retained.

### Inferring infections

For each individual, a new infection was inferred as the presence of any new *AMA1* haplotypes at a parasite(+) visit, not present in the previous parasite(+) visit. This approach is often used to identify unique infections with diverse loci such as *AMA1* ^33,34,59,61,98,100,101^. We employed two divergent approaches to parasite(+) visits with missing sequencing: (1) simulating haplotypes from cohort haplotype frequencies, and (2) omitting visits if missing sequencing. The former approach biases toward overestimating unique infections since it does not account for chronic infections persisting across multiple study visits. The latter approach implicitly assumes that unsequenced timepoints represent chronic infections, and so biases toward underestimating unique infections. To accomplish (1), we first simulated the number of unique haplotypes present (complexity of infection, or COI) from a negative binomial distribution of COI fit for each study site. The negative binomial model of COI was fit in R with the MASS package (https://cran.r-project.org/web/packages/MASS/index.html). Next, that number of haplotypes were randomly drawn from the overall haplotype frequency in the entire study population.

Among successfully sequenced samples, we observed short infections, consistent with young children’s frequent malaria episodes and subsequent antimalarial treatment (Fig S3B). Thus, in the main text we present results from (1), but analyses are checked for sensitivity to this assumption using results from (2).

Given potential within-host fluctuations of parasite densities and clones across time, in additional sensitivity analyses, we relaxed the assumption that a clone must be detected in every single parasite(+) visit by allowing a clone to persist for anywhere from 1-5 visits without being detected ^34^. Parasites were considered cleared from visits with microscopic parasite densities 14 days after treatment and from all LAMP(+) only visits 30 days after treatment. Multiple new haplotypes at the same visit were considered to represent one new infection.

### Modeling P. falciparum infection outcomes by exposure

To identify exposures impacting infection outcomes, we tested for significant predictors of infection outcomes using univariate linear mixed effect models with random effects for each person:

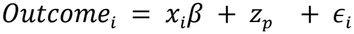

Where *x*_i_ is the predictor associated with each infection, *β* is the coefficient of the predictor, *z*_p_ is the random effect for each person, and ɛ_i_ is the residual error. Outcomes were temperature (℃) given an infection and Log_10_(parasite density) given an infection. Parasite densities for infections that were LAMP(+) were simulated from 10-100 parasites/μL using a uniform distribution. Table 3 lists all predictors by variable category. We considered all combinations of outcomes and predictors.

**Table 3:** Predictors considered for infection outcomes.

| **Predictor** | **Transformation** | **Variable type** | **Variable category** |
|---|---|---|---|
| Sex | None | Binary | Individual traits |
| Sickle cell trait/disease | None | Binary |  |
| CD36 heterozygosity | None | Binary |  |
| α-thalassemia | None | Binary |  |
| G6PD deficiency | None | Binary |  |
| Number of infections in last 3/6 months | None | Discrete | Recency of infection |
| Days since last infection | Log10 | Continuous |  |
| Monthly EIR | Log10 | Continuous | General exposure |
| Cumulative EIR | Log10 | Continuous |  |
| Age | None | Continuous |  |
| Number of malaria episodes | None | Discrete |  |
| COI | None | Discrete | Sequence-derived general exposure |
| Infection number | None | Discrete |  |
| Number of clones seen previously | None | Discrete |  |
| Fewest days since last seen any C1L haplotype in current infection | Log10 | Continuous | Antigen-specific exposure |
| Proportion of C1L haplotype(s) in infection previously exposed to | None | Continuous |  |
| Average amino acid distance of C1L haplotype in current infection to last infection | None | Continuous |  |
| Average number of previous exposures to C1L haplotype(s) in current infection | None | Continuous |  |
| Seen any C1L haplotype in current the infection in last 6 weeks | None | Binary |  |

C1L haplotypes were defined by eight polymorphic amino acids at positions 196, 197, 199, 200, 201, 204, 206, and 207 in the *AMA1* protein ^36^. For samples in which a C1L epitope had never previously been observed, time since last haplotype exposure was replaced with 3 years, which was greater than the maximum time since last haplotype exposure. In regressions, infections that occurred at under 1 year of age were omitted to avoid confounding by maternal antibodies.

All sequence-derived variables of general exposure and antigen-specific exposure were tested in multivariate, linear mixed effect models of form:

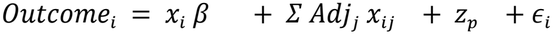

where now *x*_ij_ is the adjuster variable for a specific infection and *Adj*_j_ is the estimated coefficient of the adjuster. The multivariate models of parasite density were adjusted for days since last infection, monthly EIR, and sickle cell trait/disease. Multivariate models of temperature were adjusted for log10 parasite density, age, and sickle cell trait/disease.

Adjuster variables were chosen by testing combinations of the individual trait, recency of infection, and general exposure variables that were significant in univariate models to identify the best fitting base model of form:

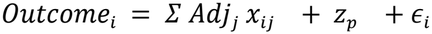

All infection outcome models were fit in R using the package lme4 (https://cran.r-project.org/web/packages/lme4/vignettes/lmer.pdf). Best fitting base models for parasite density and temperature were identified by ANOVA with an ɑ = 0.05 using the same R package.

### Longitudinal, multi-locus, multi-allele, blood-stage model of P. falciparum infections

We developed a multi-locus, multi-allele model of blood-stage *P. falciparum* infections simulating parasite densities and clinical outcomes longitudinally in individuals from 0-8 years (Fig 3). The design and validation of this model are described in detail in the Appendix. Briefly, infecting mosquito bites contain a unique combination of alleles at multiple loci drawn from population allele frequencies. With each infection, individuals develop allele-specific immunity that decays after an allele is cleared. Parasite growth is governed by a logistic growth model, with initial growth rates modified by the sum of immunity to alleles present in each parasite.

Symptomatic malaria cases occur and are treated when parasite densities reach a previously estimated fever threshold ^47^. Additional haplotypes at each allele representing genetic diversity but not impacting antigenic diversity (an “allelic niche”) can be simulated on top of already simulated individual trajectories. In this case, additional haplotypes for an allele share allele-specific immunity. Thus, an infection by any haplotype in that allelic niche modifies immunity for all haplotypes in that allelic niche.

We built four different model versions each with differing variability in immunity growth rates: No variability, locus variability, person variability, and person & locus variability. For each model version, Latin hypercube sampling of parameter space was used to run 500,000 simulations to identify the “reasonable” parameter space resulting in decreasing parasite densities by age, decreasing symptomatic malaria cases by age, and cases in at least some children in the final simulation year (age=8). To maximize successful simulation across a range of EIRs (10-250 bites/person/year), we first trimmed the parameter space for hyperparameters, which lacked a measurable biologic correlate (see Appendix for full list). We then trimmed parameter space for the remaining parameters: number of alleles (simulated 2-40), number of loci (simulated 2-100), skew in allele frequency (simulated 1-3), immunity half-life (100-1000 days), initial merozoite burst size (0.1-10 parasites/μL), and length of treatment effect (7-28 days), still maximizing successful simulations across the full range of EIRs. For model versions with any individual variability in immunity growth rates, age trends of simulated case counts, parasite density given infection, and percent of parasite(+) visits were compared to age trends in the previously published full PRISM cohort, prior to insecticide residual spraying ^47,62,63^. We only fit data to timepoints >1 year of age, as the model did not include maternal antibodies.

### Estimating inferred infections from simulations

To simulate *AMA1* sequencing, we first simulated trajectories for 90 children at an EIR from 10-60 from 0-5 years of age using default parameters. For this simulation, we allowed 10 antigenic loci, which each contributed 10% to immunity, and each locus had 10 alleles occupying 10 distinct antigenic niches. We mimicked the extensive haplotype diversity at *AMA1* by simulating 4 additional haplotypes for each allele niche, such that at this locus there were 40 different haplotypes. From these trajectories, we inferred infections as done in the PRISM birth cohort described above specifying a visit periodicity=84 days, limit of detection=50 parasites/μL, and a minimum haplotype frequency=0.5% to match conditions in the PRISM birth cohort. Pearson’s correlation coefficient was used to measure the correlation between estimated infections and true infections and between estimated infections and malaria cases. We tested if the correlation between actual and estimated infections would improve by altering the number of loci used to identify a new infection (1-4), the number of haplotypes at sequenced loci (5-80), the skew of allele frequency at sequenced locus (1-3), the visit frequency (2 weeks - every 3 mos), the sequencing limit of detection (1-500), and minimum within-host haplotype frequency (0.5-5%). We used general additive models inferred using the package gam in R (https://cran.r-project.org/web/packages/gam/gam.pdf) to test for varying relationships between parasite density and estimated infection number by limit of detection and visit frequency.

To estimate the impact of each study design variable on the accuracy of inferred infections, we calculated the univariate and partial coefficients of determination, *R*^2^*_univariate_* and *R^2^_partial_*, for each study design variable: weeks between visits, Log_10_(sequencing limit of detection), number of sequenced loci, and Log_2_(number of haplotypes), skew in allele frequency, and Log_10_(minimum haplotype frequency). The univariate *R^2^* corresponds to how much variance between the correlation of inferred and actual infections can be attributed to a specific study design variable, regardless of all other variables. The partial *R^2^* describes how much variance in outcome can be attributed to a specific variable, after adjusting for contributions from other variables.

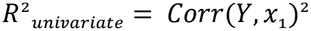

for the model

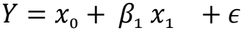

where *x_1_* refers to a specific study variable and *Y* is the correlation between actual and inferred infections.

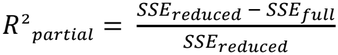

where SSE_reduced_ is the sum of squared errors for the model:

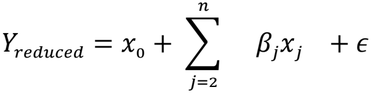

and SSE_full_ is the sum of squared errors for the model:

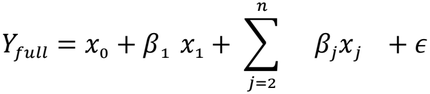

Transformations for study design variables were chosen by minimizing the Akaike Information Criterion of univariate models. All models were fit in R using the glm function in the stats package (https://www.rdocumentation.org/packages/stats/versions/3.6.2/topics/glm).

## Data Availability

Visit and entomological data for the PRISM Cohort has been previously published at ClinEpiDB: https://clinepidb.org/ce/app/workspace/analyses/DS_0ad509829e/new/details. Visit and entomological data for the PRISM2 Cohort has been previously published at ClinEpiDB: https://clinepidb.org/ce/app/workspace/analyses/DS_51b40fe2e2/new/details. Allele calls from sequence data and the code used to analyze sequence & metadata for PRISM birth cohort is at: https://github.com/cassiawag/s3timulate-ama1. Within-host model code is available at: https://github.com/cassiawag/pf-WithinHost-Model.

https://clinepidb.org/ce/app/workspace/analyses/DS_0ad509829e/new/details

## Supplementary Figures

**S1.**
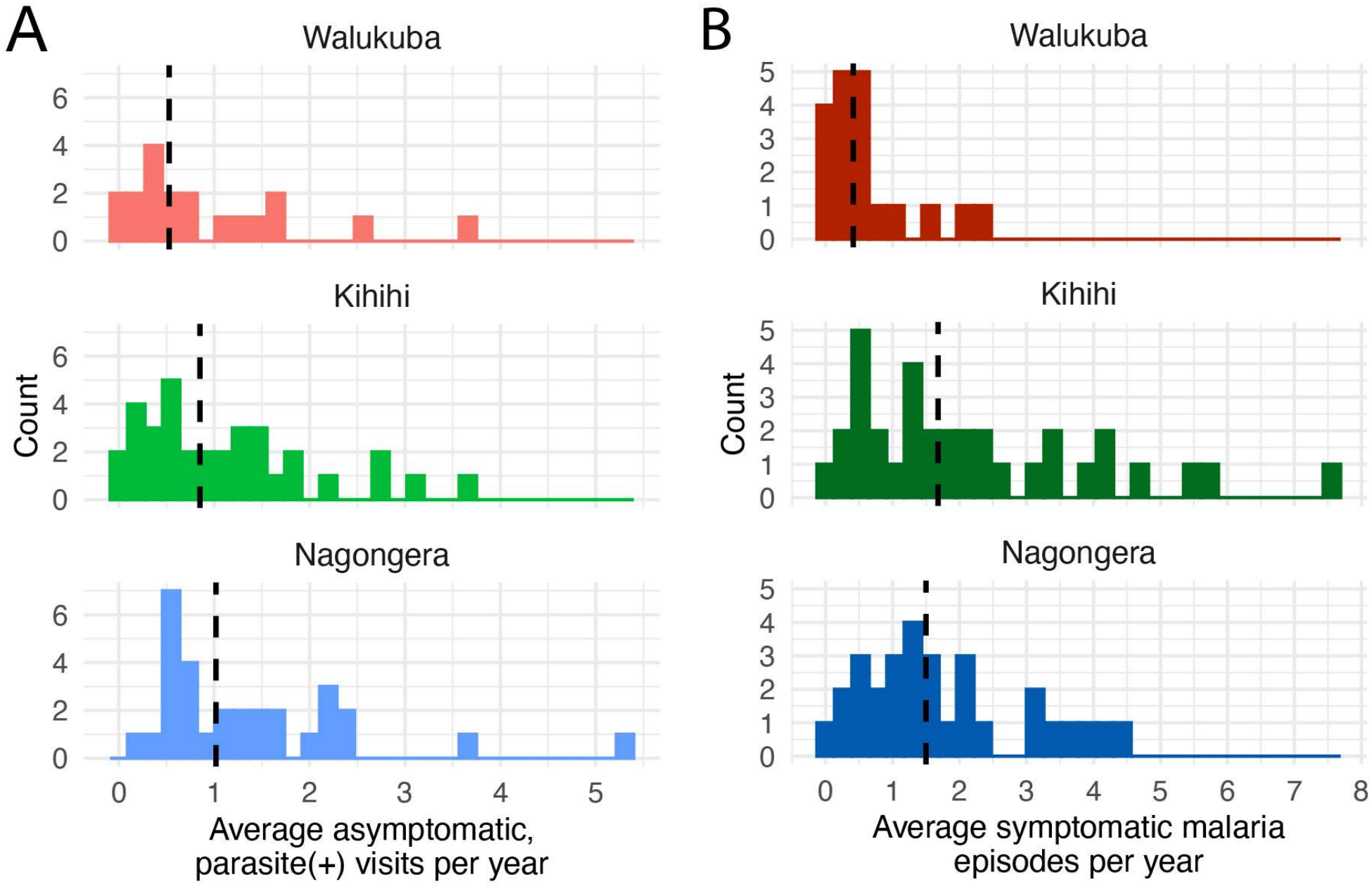
Parasitemia episodes by study site. (A) shows the average number of asymptomatic, parasite(+) study visits per individual per study year stratified by study site. (B) shows the average number of malaria episodes per individual per study year stratified by study site. Vertical lines mark median values.

**S2.**
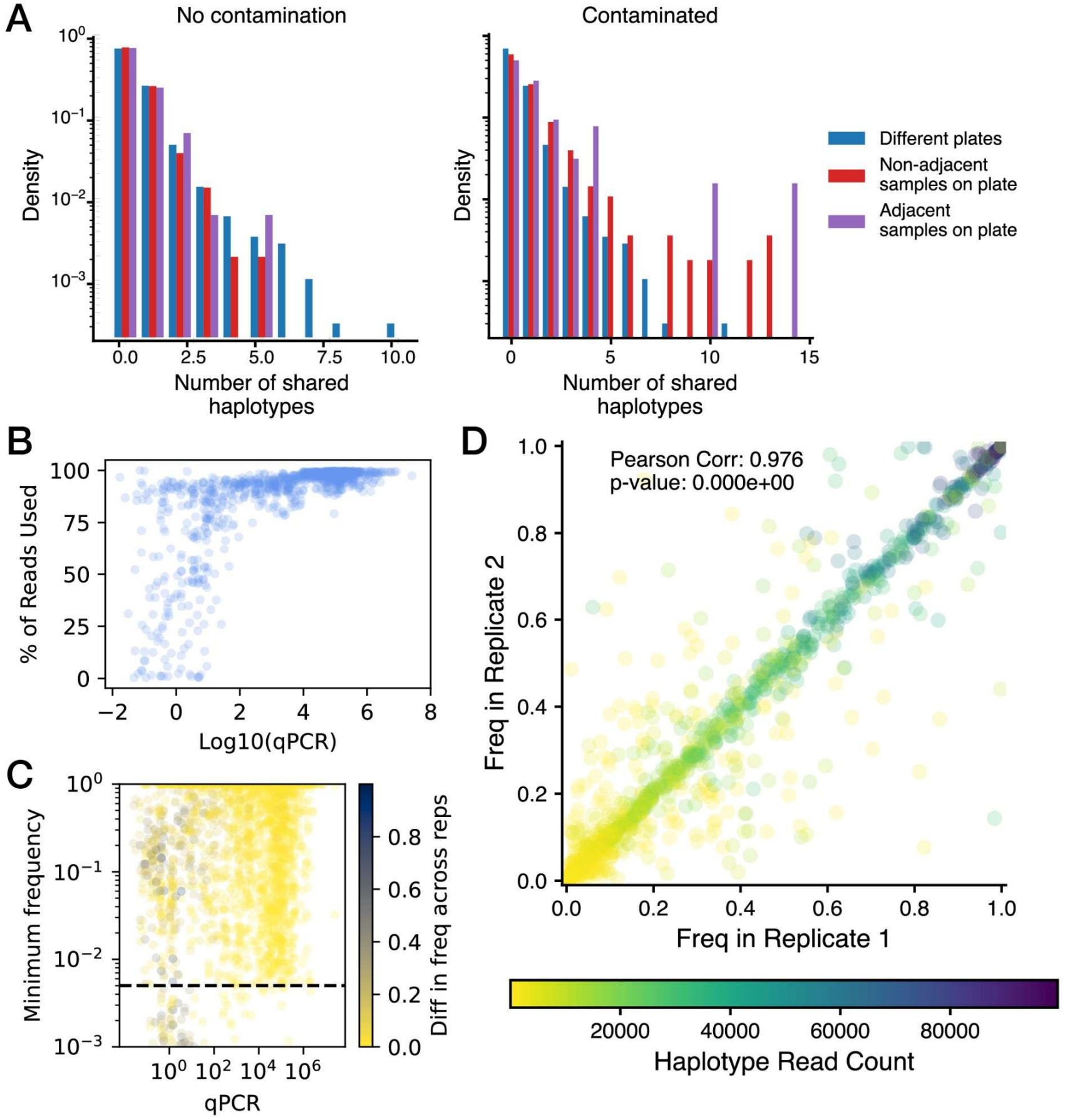
Quality control of *AMA1* sequencing. (A) We considered *AMA1* amplification plates to be contaminated if adjacent samples on plates (purple) shared a higher than expected proportion of haplotypes compared to samples on different plates (blue) and/or compared to non-adjacent samples on the same plate (red). For the 988 remaining samples after removing contaminated plates, (B) shows the percentage of reads used in haplotype clusters called by SeekDeep versus the qPCR value of the sample’s extracted DNA. For the 2636 haplotypes in those samples, (C) shows the minimum frequency in either replicate compared to the qPCR value of the sample’s extracted DNA colored by the difference in frequency across replicates. The dashed line shows the minimum frequency cutoff, 0.5%, used to filter haplotypes. (D) After filtering out contaminated plates and applying a minimum frequency cutoff, haplotype frequencies were highly correlated across replicates.

**S3.**
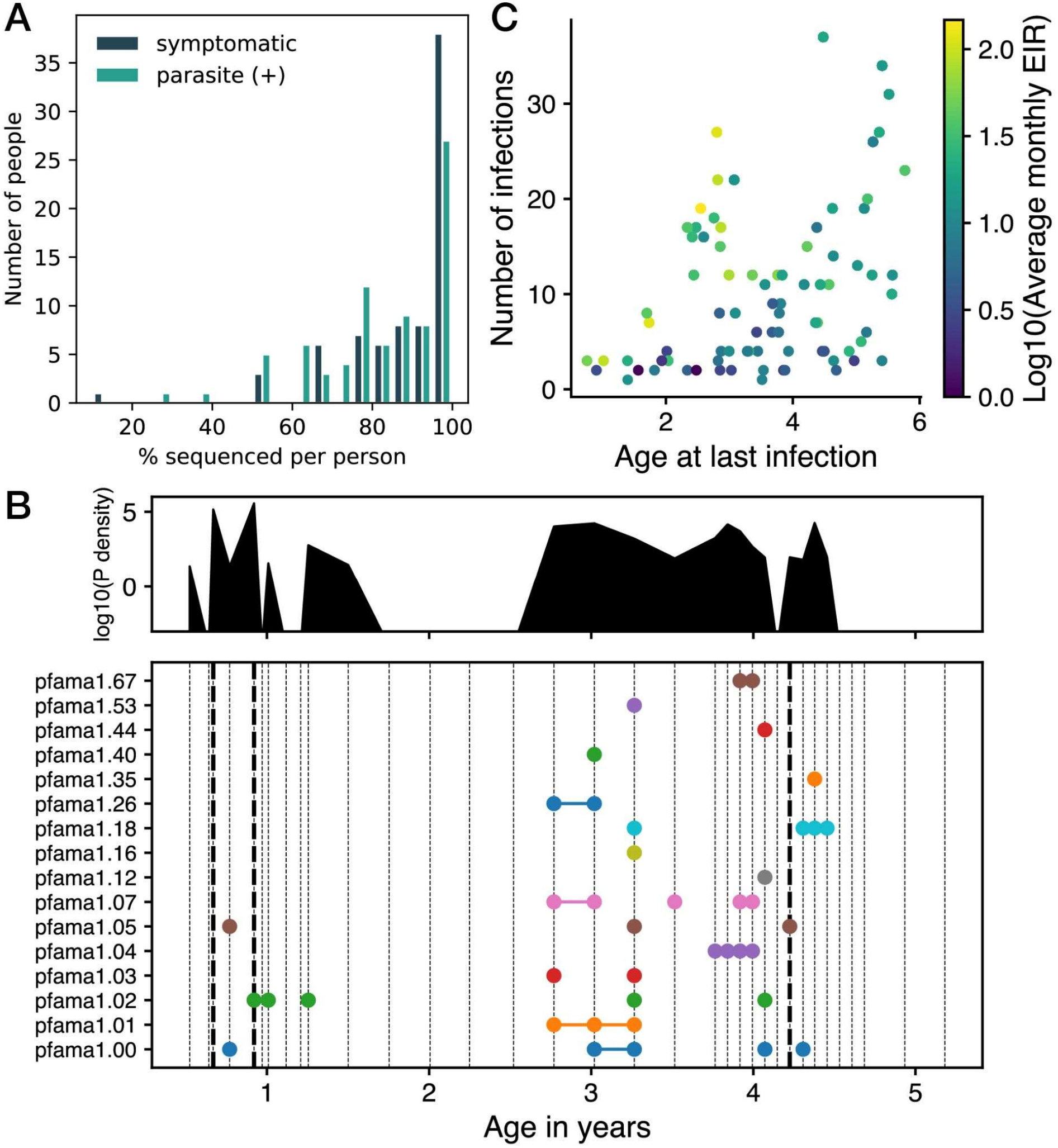
With most *P. falciparum*(+) study visits sequenced, new infections inferred as presence of new *AMA1* haplotype. (A) For each of the 82 individuals with any *AMA1* sequencing in the birth cohort, we calculated the percentage of symptomatic malaria episodes (navy, n=499) and parasite(+) visits (teal, n=765) with successful *AMA1* sequencing. (B) Example timeline for a densely sequenced individual demonstrating frequent new *AMA1* haplotypes. Total parasite densities determined by microscopy and/or LAMP assays are shown above. Thin dashed lines represent study visit dates, and thick dashed lines show symptomatic malaria episodes treated with antimalarials. Colored dots represent the *AMA1* haplotypes sequenced. Connecting lines denote haplotypes which appear in consecutive visits. New infections were identified by new haplotypes unseen in the previous parasite(+) visit. (C) shows the total number of infections inferred for 82 individuals with any *AMA1* sequencing by age during the last infection in the study. Points are colored by the average monthly, household EIR during study period.

**S4.**
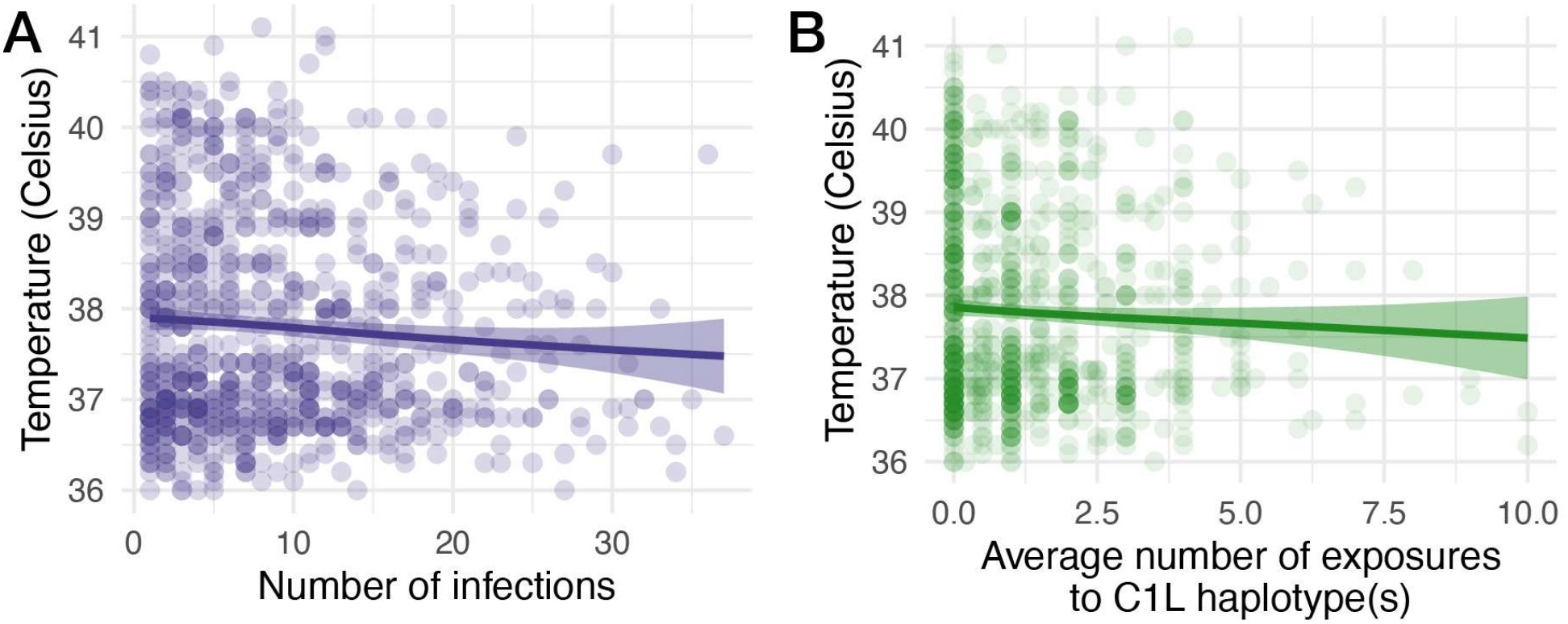
Number of infections and number of exposures to C1L haplotypes by temperature. For inferred infections in the birth cohort, we show the relationships between temperature (℃) on the y-axis and (A) number of infections or (B) average number of previous exposures to the C1L haplotype(s) present in the current infection. Lines with 95% confidence intervals depict the relationship inferred by a general additive model.

**S5.**
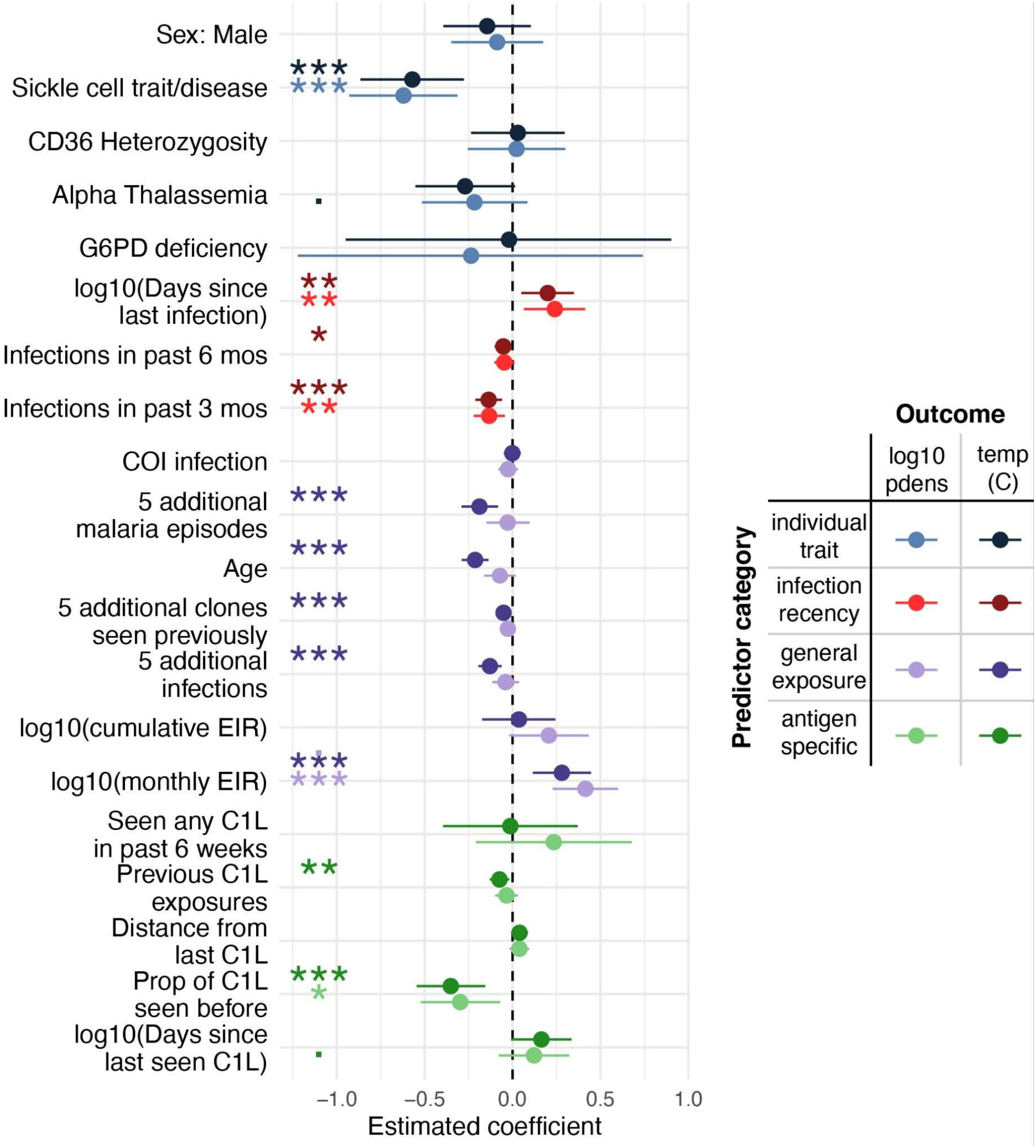
Univariate models of disease outcomes by individual trait, general exposure, waning immunity, and antigen specific predictors. Univariate, linear, mixed effect models with random effects for individuals were fit for *P. falciparum* infection outcomes of temperature (℃) (dark) and Log10(parasite density) (light). Predictor variables specified on the y-axis are colored by their categories: individual trait (blue), recency of infection (red), general exposure (purple), and antigen specific exposure (green). Coefficients significantly different from zero at are denoted by: • = 90% CI, *= 95% CI, **= 99% CI, and ***= 99.9% CI.

**S6.**
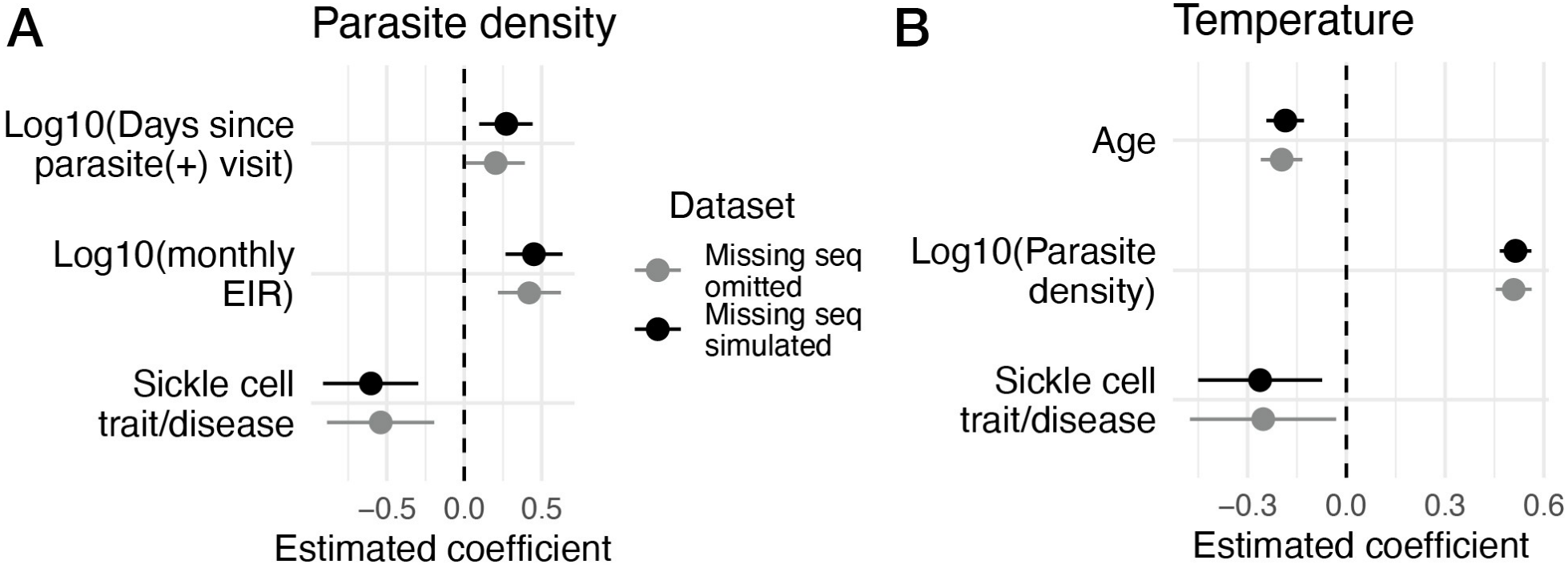
Base model for parasite density and temperature. Estimated coefficients for the best fitting, linear, mixed effect models of parasite density (A) measured on log10 scale and temperature (B) measured in ℃ for inferred infections in the birth cohort. Black shows results for the dataset in which missing sequencing data was simulated while grey shows results for the dataset in which timepoints with missing sequencing were omitted.

**S7.**
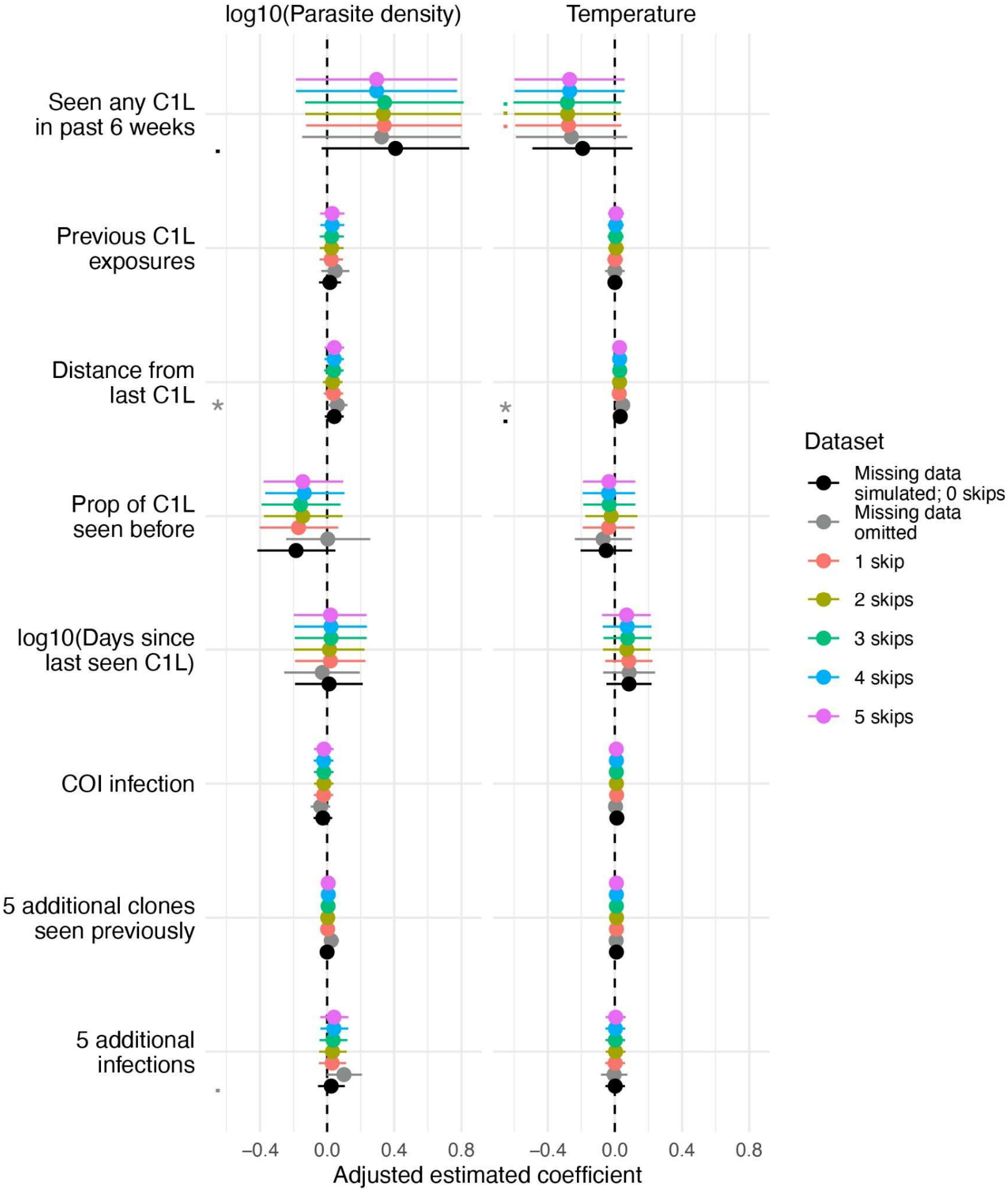
Estimates of sequence-derived metrics of general or C1L-specific exposure are robust to imperfect haplotype detection and missing sequence data. The estimated coefficients for sequence-derived metrics of general or C1L-specific exposure from adjusted linear mixed effect models of log10(parasites/μL) (left) or temperature ( ℃) (right). All models include fixed effects for the variable on the y-axis, sickle cell trait/disease, and individual-level random effects. Additionally, the parasite density model is adjusted for log10(monthly EIR) and log10(days since last parasite(+) study visit) while temperature model is adjusted for log10(parasites/μL) and age. Black shows results when missing sequence data is simulated, and clones must be detected in every single parasite(+) visit to be present; these estimates are identical to those shown in Fig 2C. Silver shows estimates with missing sequence data omitted but still requiring clones be detected in every single parasite(+) visit to be present. Colored estimates show results from relaxing the assumption that a clone may be detected in every single parasite(+) visit by allowing a clone to persist from 1-5 visits without detection (red = 1 skipped visit, yellow = 2 skipped visits, green = 3 skipped visits, blue = 4 skipped visits, pink = 5 skipped visits).

**S8.**
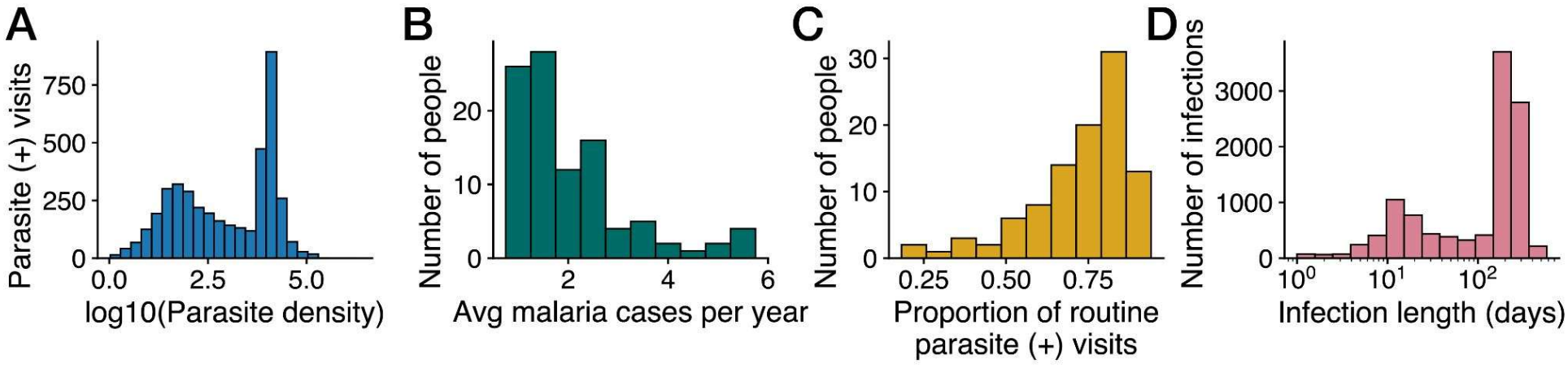
Cross-sectional estimates for *Pf* metrics from modeled cohort. Distributes of parasitemia (A), malaria cases (B), proportion of routine study visits with parasitemia (C), and true infection length (D) in a 100-person cohort simulated from 0-8 years of age using default parameters for model with individual and locus variability in immunity growth rates. To calculate metrics, a detection threshold of 1 parasite/μL was used with routine study visits every 84 days.

**S9.**
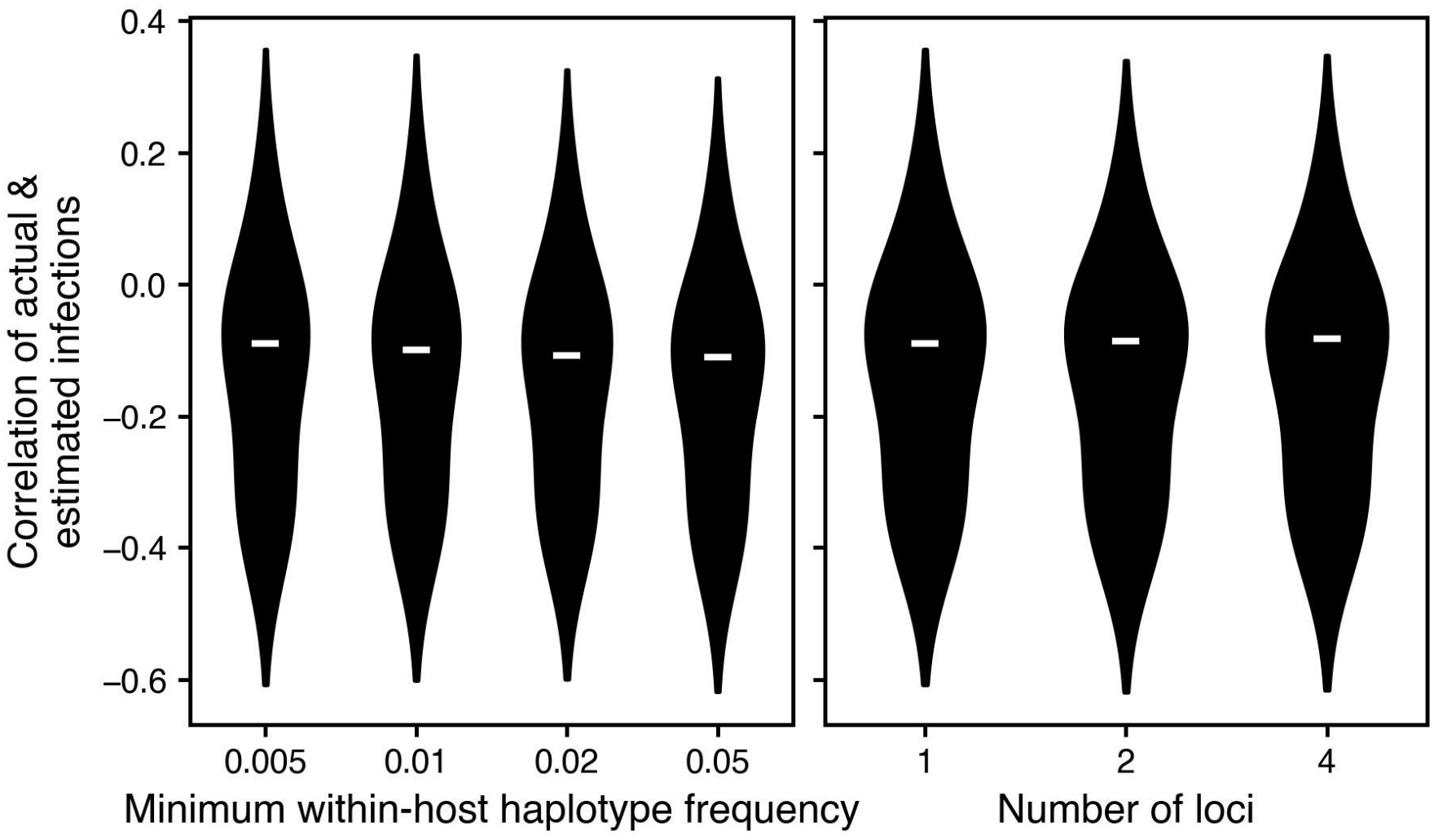
Correlation coefficients between actual and estimated infections do not improve with altered minimum haplotype frequencies or number of sequenced loci. We simulated *AMA1* sequence data, inferred infections, and calculated the Pearson’s Correlation Coefficient between estimated and actual infections for 10 simulated cohorts (n=90 people per cohort) for a range of minimum haplotype frequencies and number of sequenced loci. Default simulation values: routine visit frequency=84 days, sequencing limit of detection=50 parasites/μL, minimum haplotype frequency=0.5%, haplotypes at sequenced locus=40, number of sequenced loci=1, and allele frequency skew = 2.

**S10.**
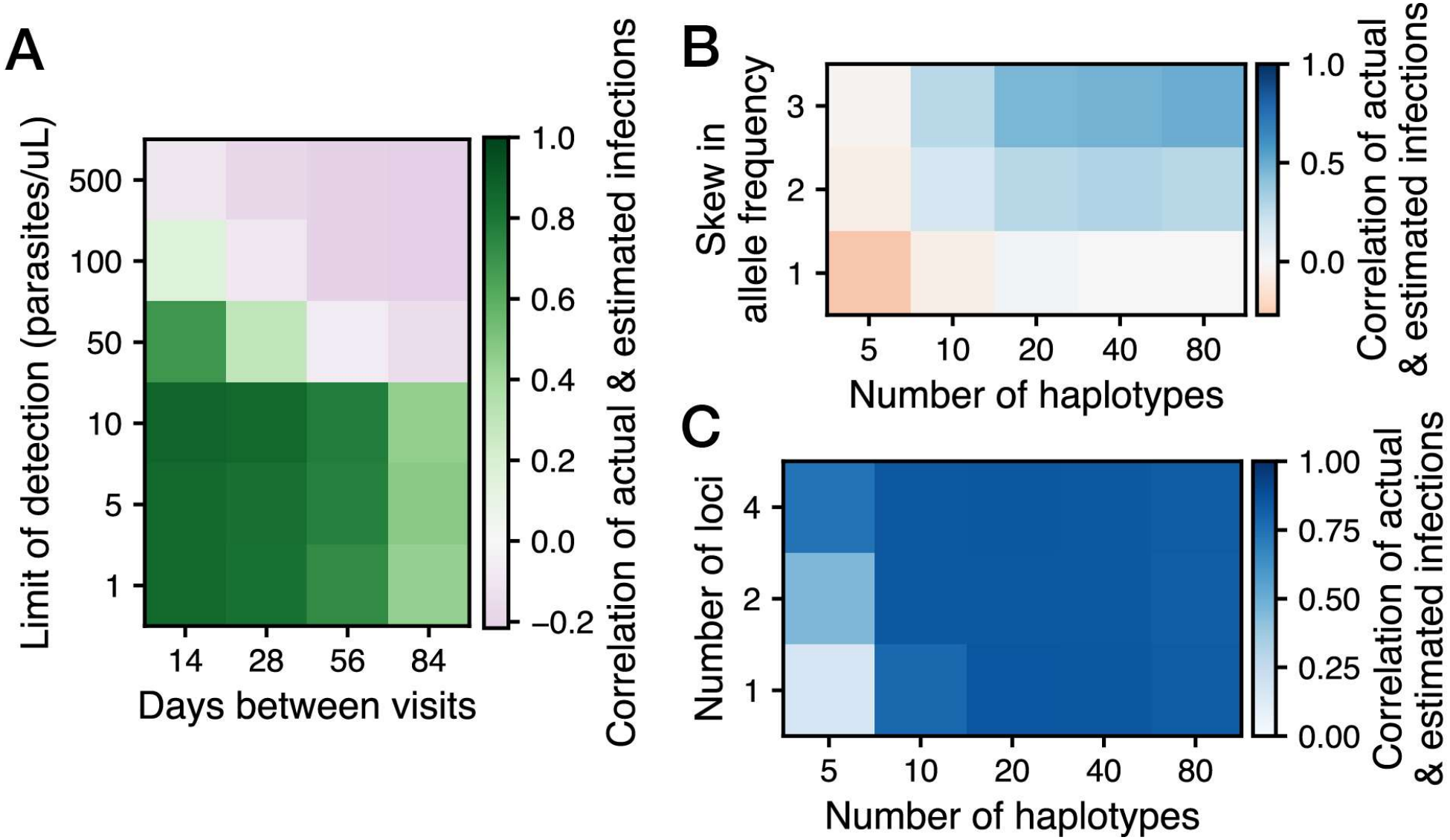
Bivariate relationships of study design variables on infection inference. Heatmaps display the mean correlation of actual and estimated infections by sequencing limit of detection (LOD) vs. visit frequency (A), the skew in allele frequency vs. number of haplotypes per locus (B), and number of sequenced loci vs. number of haplotypes per locus across 10 simulated cohorts (n=90 people per cohort). For all sims, the minimum within-host haplotype frequency was 0.5%. In (A), sequencing was simulated from an allele skew frequency=2, haplotypes=40, & sequenced loci=1. In (B), sequencing was simulated with LOD=10 parasites/μL, visit frequency=28 days, & sequenced loci=1. In (C), sequencing was simulated with LOD=10 parasites/μL, visit frequency=28 days, & allele skew frequency=2.

**S11.**
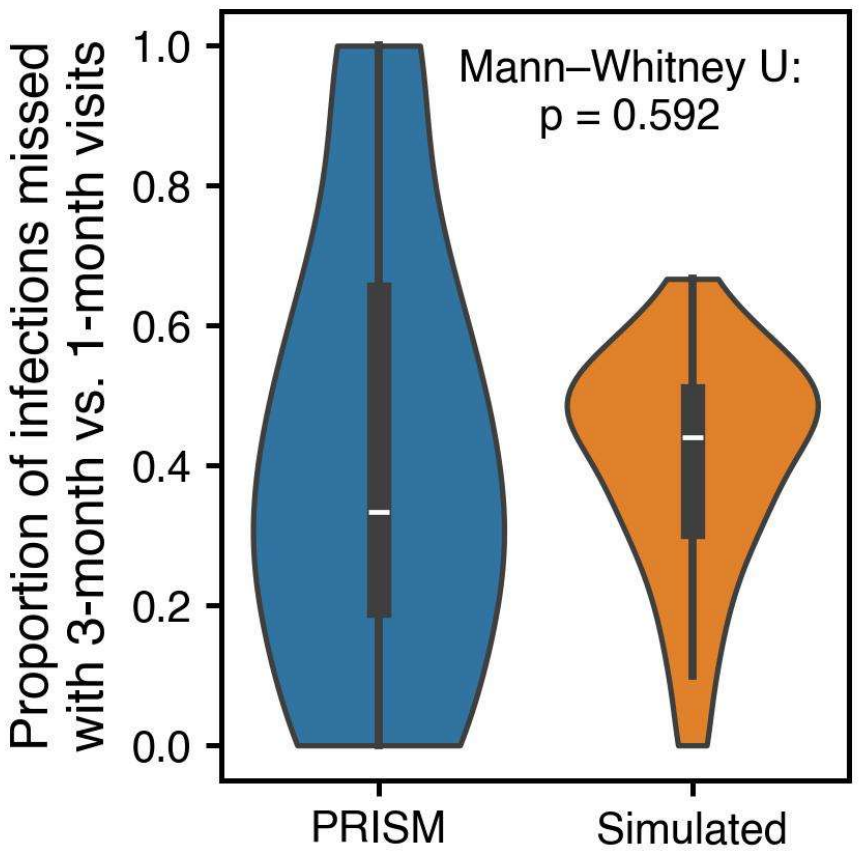
Proportion of infections missed by downsampling 1-month visits to 3-month visits in PRISM cohort & simulated cohort. For the PRISM study period with monthly visits, we estimated the proportion of infections missed per individual if study visits were downsampled to 3 mos and compared results to a simulated cohort using a sequencing limit of detection=50 parasites/μL, minimum haplotype frequency=0.5%, haplotypes at sequenced locus=40, & number of sequenced loci=1.

## Supplemental Tables

**Table S1.** Population *AMA1* haplotype frequency by reads in birth cohort.

| ***AMA1* haplotype** | **Population frequency** |
|---|---|
| pfama1.03 | 0.098 |
| pfama1.00 | 0.092 |
| pfama1.01 | 0.087 |
| pfama1.02 | 0.076 |
| pfama1.04 | 0.061 |
| pfama1.05 | 0.057 |
| pfama1.07 | 0.049 |
| pfama1.11 | 0.045 |
| pfama1.10 | 0.037 |
| pfama1.06 | 0.036 |
| pfama1.09 | 0.031 |
| pfama1.08 | 0.030 |
| pfama1.17 | 0.024 |
| pfama1.45 | 0.020 |
| pfama1.25 | 0.020 |
| pfama1.12 | 0.019 |
| pfama1.13 | 0.017 |
| pfama1.20 | 0.017 |
| pfama1.21 | 0.016 |
| pfama1.16 | 0.015 |
| pfama1.23 | 0.014 |
| pfama1.15 | 0.014 |
| pfama1.19 | 0.012 |
| pfama1.29 | 0.011 |
| pfama1.18 | 0.011 |
| pfama1.14 | 0.0091 |
| pfama1.36 | 0.0088 |
| pfama1.28 | 0.0083 |
| pfama1.24 | 0.0071 |
| pfama1.26 | 0.0065 |
| pfama1.31 | 0.0057 |
| pfama1.35 | 0.0046 |
| pfama1.51 | 0.0033 |
| pfama1.67 | 0.0028 |
| pfama1.33 | 0.0027 |
| pfama1.39 | 0.0026 |
| pfama1.32 | 0.0022 |
| pfama1.49 | 0.0022 |
| pfama1.55 | 0.0022 |
| pfama1.22 | 0.0021 |
| pfama1.53 | 0.0018 |
| pfama1.40 | 0.0016 |
| pfama1.101 | 0.0015 |
| pfama1.92 | 0.0014 |
| pfama1.47 | 0.0013 |
| pfama1.34 | 0.0013 |
| pfama1.58 | 0.0012 |
| pfama1.54 | 0.0011 |
| pfama1.30 | 0.0011 |
| pfama1.80 | 0.0011 |
| pfama1.42 | 0.00091 |
| pfama1.44 | 0.00088 |
| pfama1.38 | 0.00079 |
| pfama1.69 | 0.00069 |
| pfama1.150 | 0.00042 |
| pfama1.43 | 0.00038 |
| pfama1.59 | 0.00028 |
| pfama1.27 | 0.00024 |
| pfama1.52 | 0.00017 |
| pfama1.78 | 0.00011 |
| pfama1.61 | 7.2E-06 |
| pfama1.70 | 2.2E-06 |

## APPENDIX: Design and fit of multi-locus, multi-allele, longitudinal model of blood-stage *P. falciparum* infections

We aimed to model *P. falciparum* infection dynamics across time in individuals to explore how parasite DNA sequencing can be used to (a) identify new infections and (b) quantify the impact of parasite exposure, both general and antigen-specific, on infection outcomes. However, most antigen-specific models of *P. falciparum* infection focus on multi-copy antigens such as *var* genes, which cannot be used to uniquely identify infections since expression switches across a single infection ^1,2^. Instead, we focused on single-copy antigens, which are typical sequencing targets to identify new infections and represent vaccine antigens ^3–6^. We aimed to capture not just antigenic diversity at a single locus/gene but across the many different antigens expressed during blood-stage *P. falciparum* infections ^7^. However, pre-existing malaria models did not include the multi-allele, multi-locus framework necessary. Pinkevych et al modeled multi-strain malaria by age, but only at a single locus ^8^. McKenzie and Bossert modeled multi-allelic, multi-locus dynamics but only at two loci each with four alleles ^9^. Their model was fit to individual infections from the malariatherapy datasets, rather than longitudinal trajectories of individuals as they age ^10–12^. Therefore, we developed an individual-based, multi-locus, multi-allele model of *P. falciparum* infections simulating parasite densities and clinical outcomes longitudinally in individuals from 0-8 years.

### Model design

Like McKenzie and Bossert, our model did not encompass the fine-scale dynamics of individual infections. Since we were interested in single-copy antigens, we did not model switching of antigen expression at *var* genes, which are thought to underlie the length of infections and cyclical bursts of parasitemia in a single infection ^13^. We also did not model the dynamics of the 48-hour parasite life cycle or red blood cell availability.

Our model focused on the long-term dynamics of blood-stage *P. falciparum* infections, so we represented preerythrocytic control by a parameter, *limm,* representing the proportion of parasite bites that passed through the pre-ethrythrocytic stage into blood-stage infections.

Rather than modeling a delayed time from parasite bite to blood-stage burst, we modeled merozoites bursting into the bloodstream at a daily average rate, λ, with time between bursts drawn from an exponential distribution:

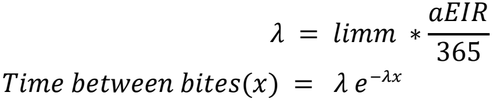

where *aEIR* corresponds to the annual entomologic inoculation rate. Infection parasites contain some number of loci, *l*, and alleles at each locus are drawn from population allele frequencies specified by a power distribution of shape, *s*:

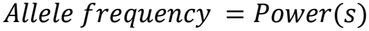

This frequency is then converted into a specific allelic state by multiplying the frequency times the number of alleles, *a,* at a locus and rounding up to the next integer.

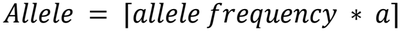

Thus, each parasite’s genotype, ***g,*** is a vector representing the unique combination of alleles at each locus. In this system, each locus can have a variable number of total alleles. Merozoite burst sizes were simulated from a log-normal distribution with a variance parameter, *mshape,* and a scale, *mz,* representing the median number of merozoites:

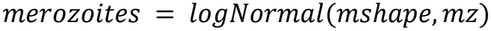

Upon entering the bloodstream, parasites grow under a logistic growth model, per growth rate, *r,* and maximum parasite density, *K.* Based on obsersved parasite densities in malaria naïve individuals, we set *K*=10^6^ parasites/uL ^11^. The starting *r*_0_ each parasite is simulated from a normal distribution with mean, *<u>r</u>*<u>_0_</u>, and scale, *rscale*:

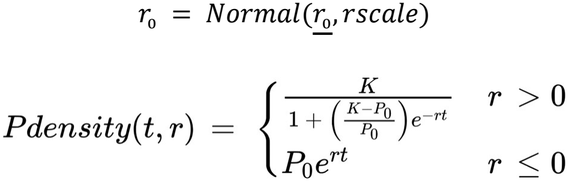

We fixed *<u>r</u>*<u>_0_</u> *=* 0.9, per estimates from controlled human malaria infections (CHMI) ^14^. Fourteen days after an infection starts, individuals develop allele-specific immunity, *I*_allele_, at an immunity growth rate, *i*_allele_, which wanes upon infection clearance with a half-life, *t*_1/2_. The total immunity against a parasite is simply the sum of allelic immunity to that parasite multiplied by the weight, ***w***, a vector representing the contribution of each locus to total immunity, where Σ ***w*** = 1.

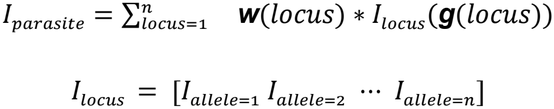

*I*_parasite_ modifies the parasite growth rate according to the following sigmoidal curve, where *r*_end_= final parasite growth rate, *x*_h_= the inflection point for immunity change, and *b* controls the intensity of the immune effect:

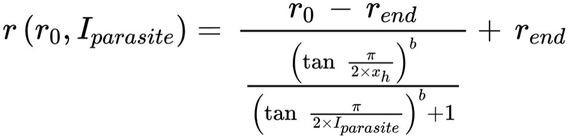

An effective immune response to *P. falciparum* must control the parasite at each stage of its lifecycle, so we fixed *x*_h_=0.5 and *b*=-1, so that parasite growth rate does not = 0 until *I*_parasite_ is >0.95 (Fig. 1). Malaria cases occurred when parasite densities reached a specific fever threshold. We used age-varying and transmission intensity-varying fever thresholds as previously estimated ^15^. Since we were modeling children in a study cohort, we assumed all malaria cases were treated. Thus, when parasite densities reached the fever threshold for that age and transmission intensity, treatment cleared all parasites, resetting parasite density to zero and preventing new infections for some number of days represented by the variable, *treatment* ^16^. We updated immunity and parasite densities daily, and when a parasite strain reached the *P*_gone_ threshold=0.001 parasites/uL, it was cleared from the person.

**Fig 1.**
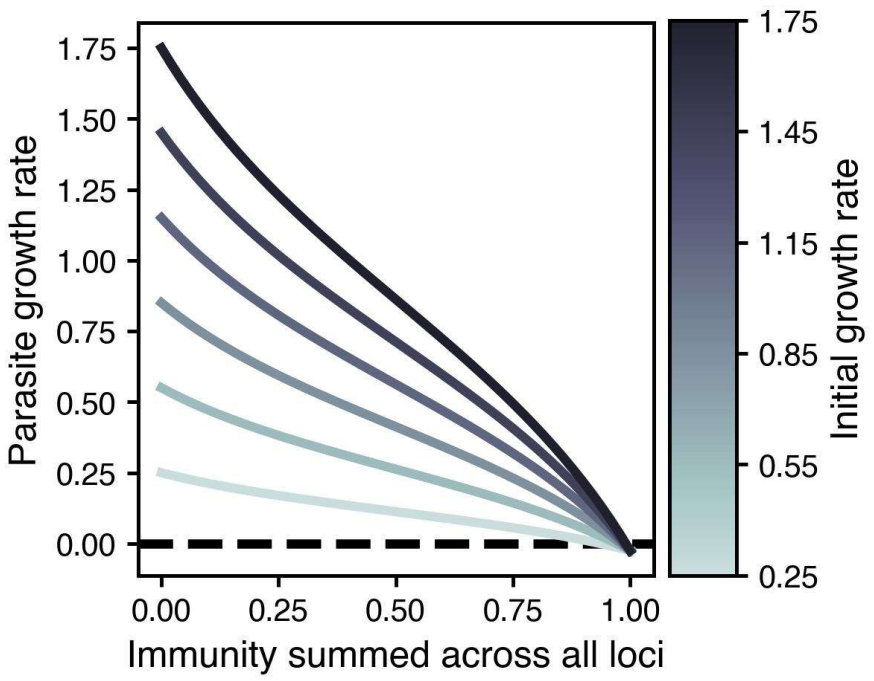
Initial parasite growth rate modulated by total immunity to alleles in a parasite

We considered four different ways to model the rate at which individuals develop allele-specific immunity, *i*_allele_:

1. **No variability** across all individuals, loci, and alleles. As the simplest case, this requires the fewest assumptions.

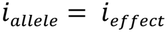
2. **Locus variability:** No variability across individuals, but a different immunity growth rate for each locus pulled from a Beta distribution. This case is consistent with literature describing a range of immunogenicity across *P. falciparum* proteins ^17^.

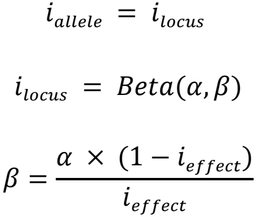
3. **Individual variability:** Each individual develops immunity at a different rate drawn from a Beta distribution, but in that individual, the rate is the same for all loci and all alleles. This case accounts for an individual’s different inherent abilities to develop immunity, due to host genotypic effects, like sickle cell trait ^18^.

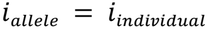

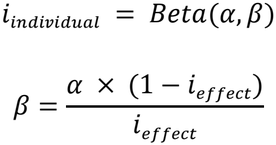
4. **Individual and locus variability:** Each individual develops immunity at a different rate drawn from a Beta distribution and at each locus, immunity is developed at a different rate drawn from a Beta distribution. For all alleles at a locus, the rate at which immunity is developed is the product of the individual and locus rates. This case combines variation in immunogenicity of proteins and host genotypic effects.

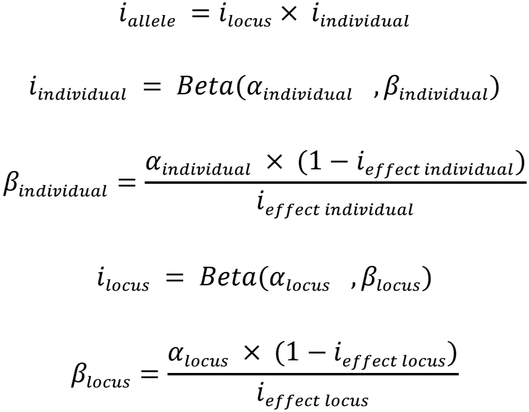

To simulate additional sequence diversity, we introduced a new parameter, ***x*,** a vector with the number of haplotypes per allele at each locus. Haplotypes within the same allelic niche have complete cross-immunity, so different haplotypes will identically interact with immunity, resulting in the same parasite growth rates across time, i.e. haplotypes within the same allelic niche are exchangeable. After simulating individual trajectories, we simulate additional haplotypes for each allele, randomly reclassifying infections for each allele by haplotype and splitting out parasite densities by haplotype:

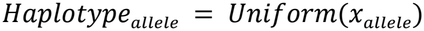

### Identifying model parameter space

For each of the four models with different approaches to developing immunity, we used Latin Hypercube sampling to generate parameter combinations for 500,000 simulations to identify parameter space recapitulating immunity trends in real data ^15,19^. Table 1 lists all simulated parameter ranges. We classified simulations as reasonable if cases and parasite density decreased with age, and at least some individuals had symptomatic malaria in the last simulated year (age=8). Cases went down if a Wald Test was significant for the linear regression of:

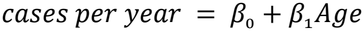

Similarly, parasite densities were determined to be decreasing if a Wald test was significant for the linear regression of:

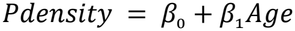

Linear models were fit using Scipy v1.11.4. We used a significance level of ɑ=0.05. For these simulations, the weight at each locus was proportional to the number of loci:

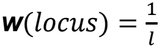

We initially narrowed parameter space for “hyperparameters” which lacked a clear, measurable biologic correlate. Hyperparameters were: variance of merozoite burst size, variance of initial parasite growth rate, parasite growth rate at full immunity, pre-erythrocytic immunity, mean immunity growth rates, and shape parameters for the immunity growth rates. Parameter space was narrowed until further increases in the proportion of successful simulations were negligible. After fixing parameter space for hyperparameters, we then narrowed parameter space for number of alleles, number of loci, allele skew, and immunity half-life, merozoite burst size, and length of treatment effect. Figures 2–5 show the simulated parameter space and the successful parameter range for all parameters plotted against EIR in each model.

Successful parameter space across all transmission intensities existed for the models with individual variability. However, all these models required constraints on the immunity half-life (Fig 6) and number of alleles (Fig 7). In the model with person variability, immunity half-life had to be constrained to ≥500 days to achieve stable success rates. Similarly, the model with person and locus variability required immunity half-life to be ≥600 days. For the model to be successful across the full range of EIR, number of alleles had distinct, narrow ranges for each model (Fig 7). For the model with person variability, number of alleles was constrained to 15-30 whereas for the model with person & locus variability, number of alleles was constrained from 8-20.

**Fig 2.**
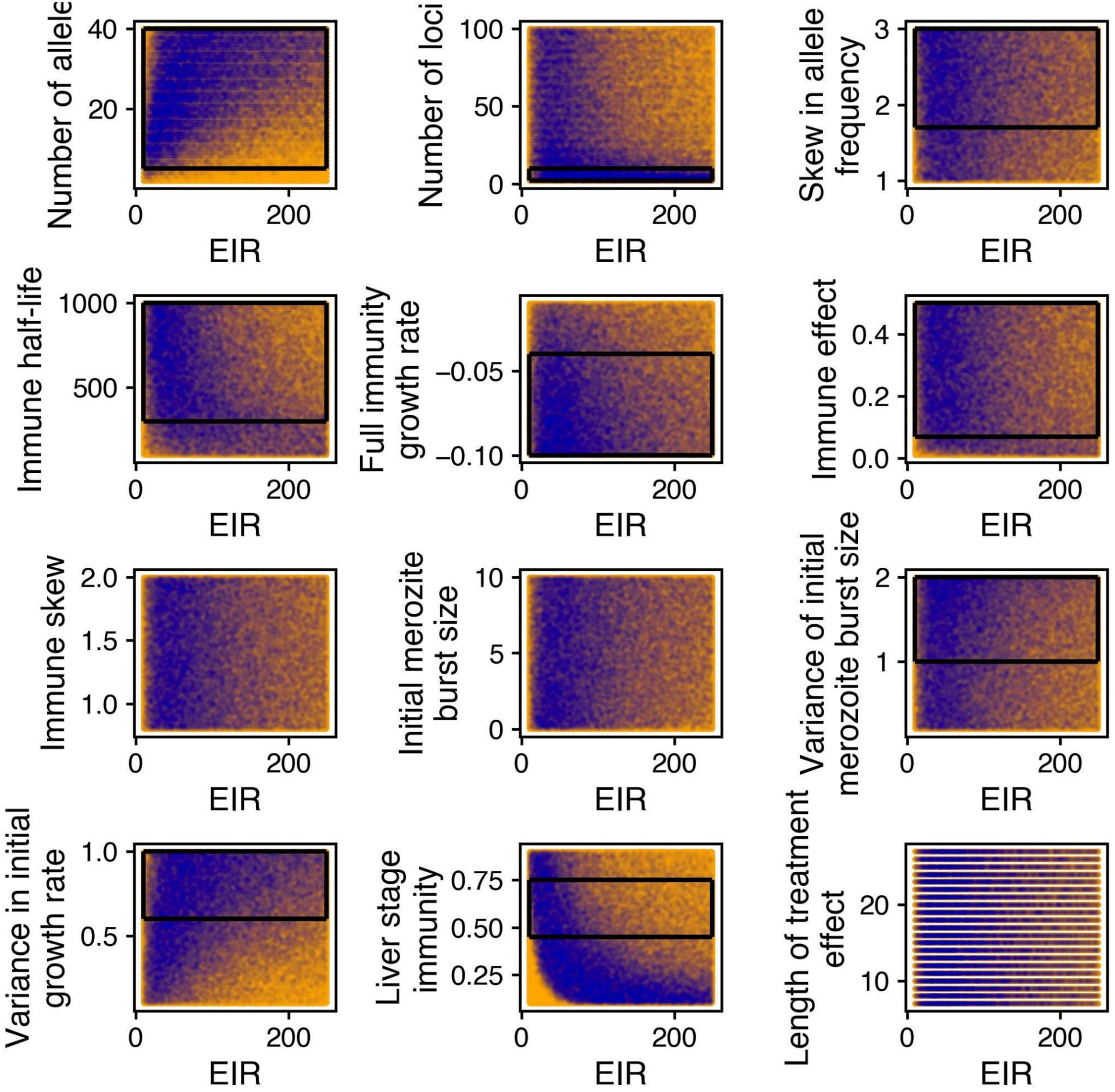
Simulated and successful parameter space by transmission intensity for model 1 with no variability in development of immunity. Here, we show parameter ranges (y-axis) by EIR (x-axis) for 500,000 simulations of the model without any variability in the development of immunity. Reasonable simulations are colored blue while unreasonable simulations are colored in orange. Black boxes show narrowed parameter spaces maximizing successful simulations.

**Fig 3.**
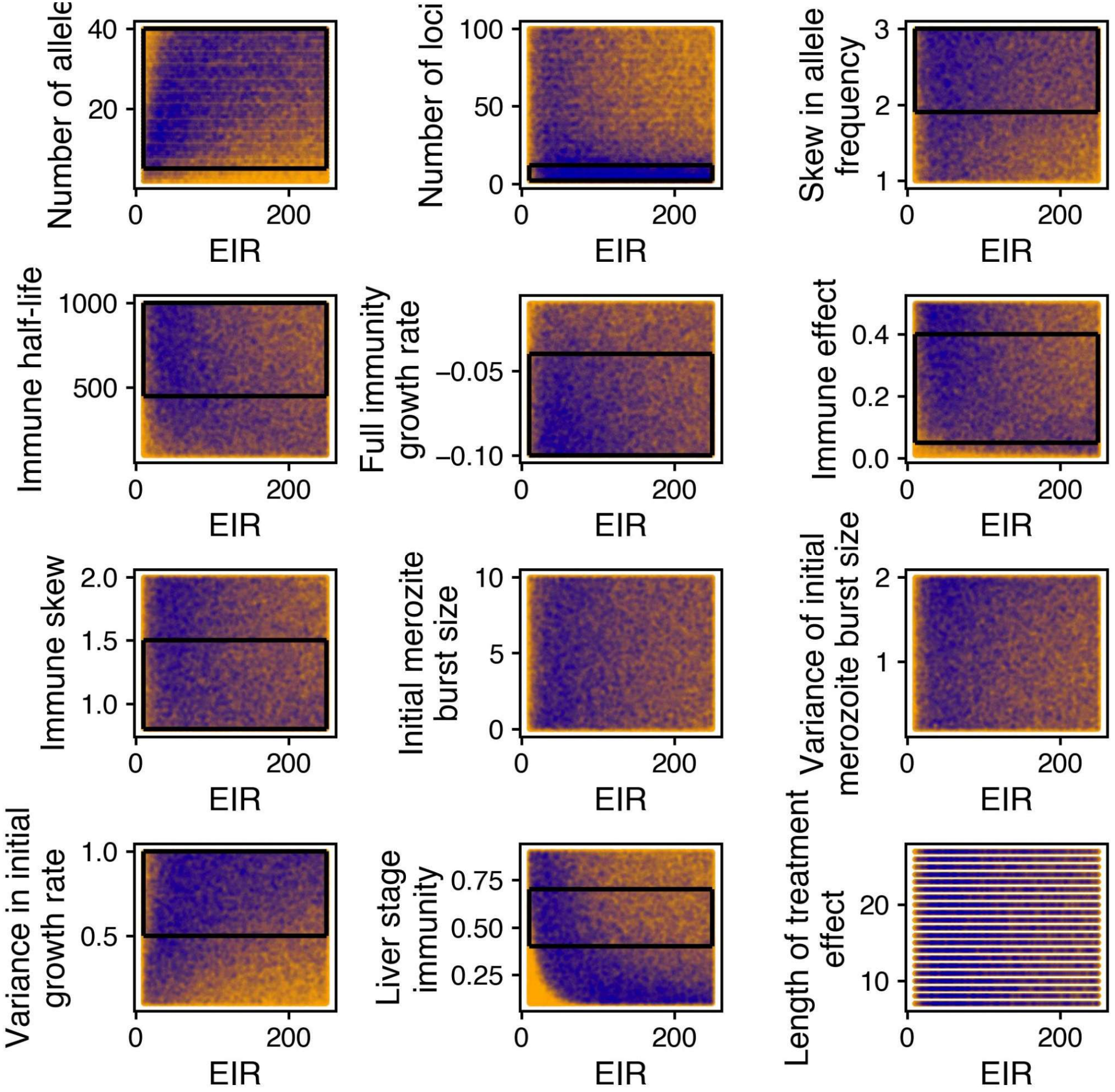
Simulated and successful parameter space by transmission intensity for model 2 with locus variability in development of immunity. Here, we show parameter ranges (y-axis) by EIR (x-axis) for 500,000 simulations of the model with locus variability in the development of immunity. Reasonable simulations are colored blue while unreasonable simulations are colored in orange. Black boxes show narrowed parameter spaces maximizing successful simulations.

**Fig 4.**
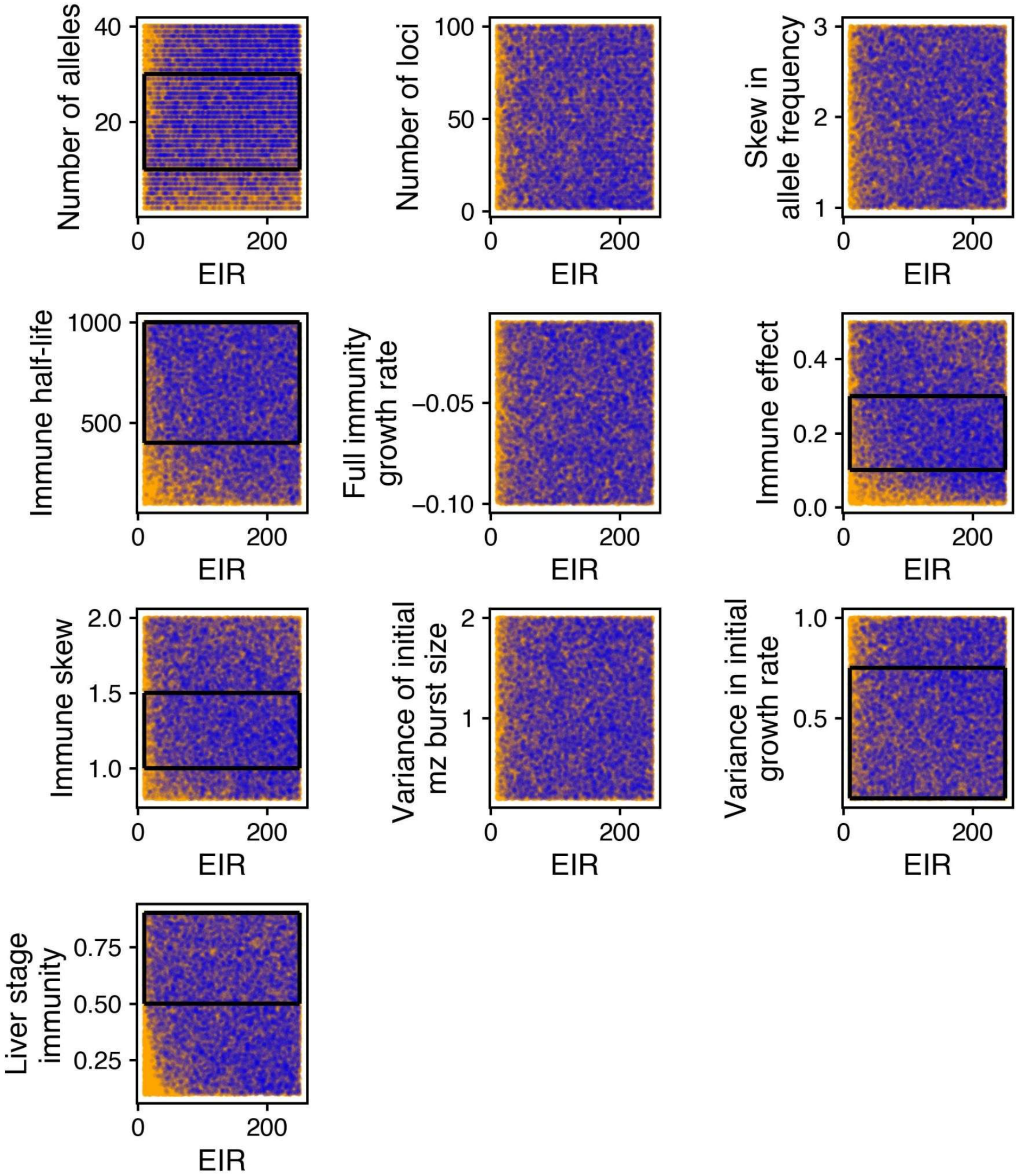
Simulated and successful parameter space by transmission intensity for model 3 with individual variability in development of immunity. Here, we show parameter ranges (y-axis) by EIR (x-axis) for 500,000 simulations of the model with individual variability in the development of immunity. Reasonable simulations are colored blue while unreasonable simulations are colored in orange. Black boxes show narrowed parameter spaces maximizing successful simulations.

**Fig 5.**
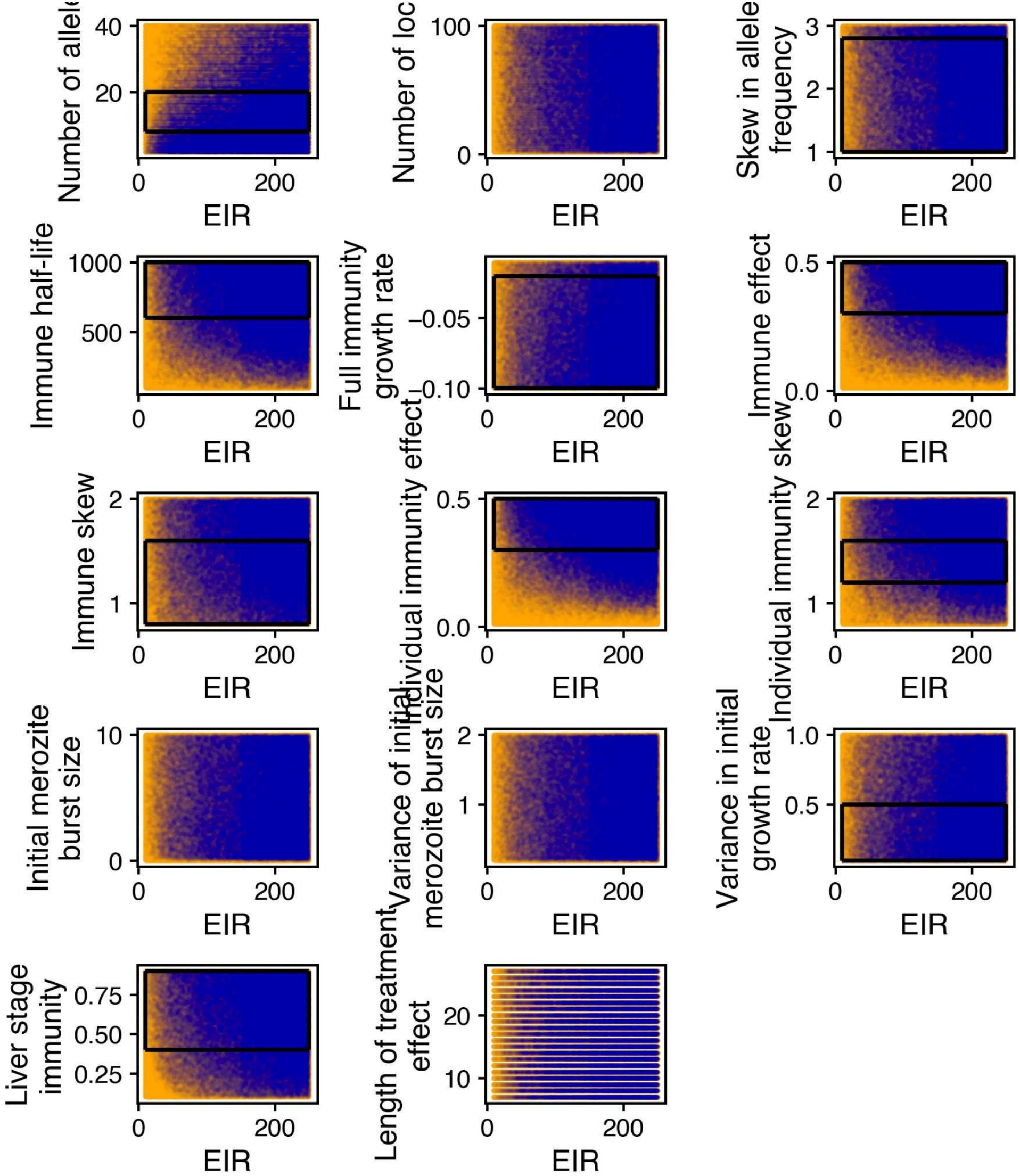
Simulated and successful parameter space by transmission intensity for model 4 with individual and locus variability in development of immunity. Here, we show parameter ranges (y-axis) by EIR (x-axis) for 500,000 simulations of the model with individual and locus variability in the development of immunity. Reasonable simulations are colored blue while unreasonable simulations are colored in orange. Black boxes show narrowed parameter spaces maximizing successful simulations.

**Fig 6.**
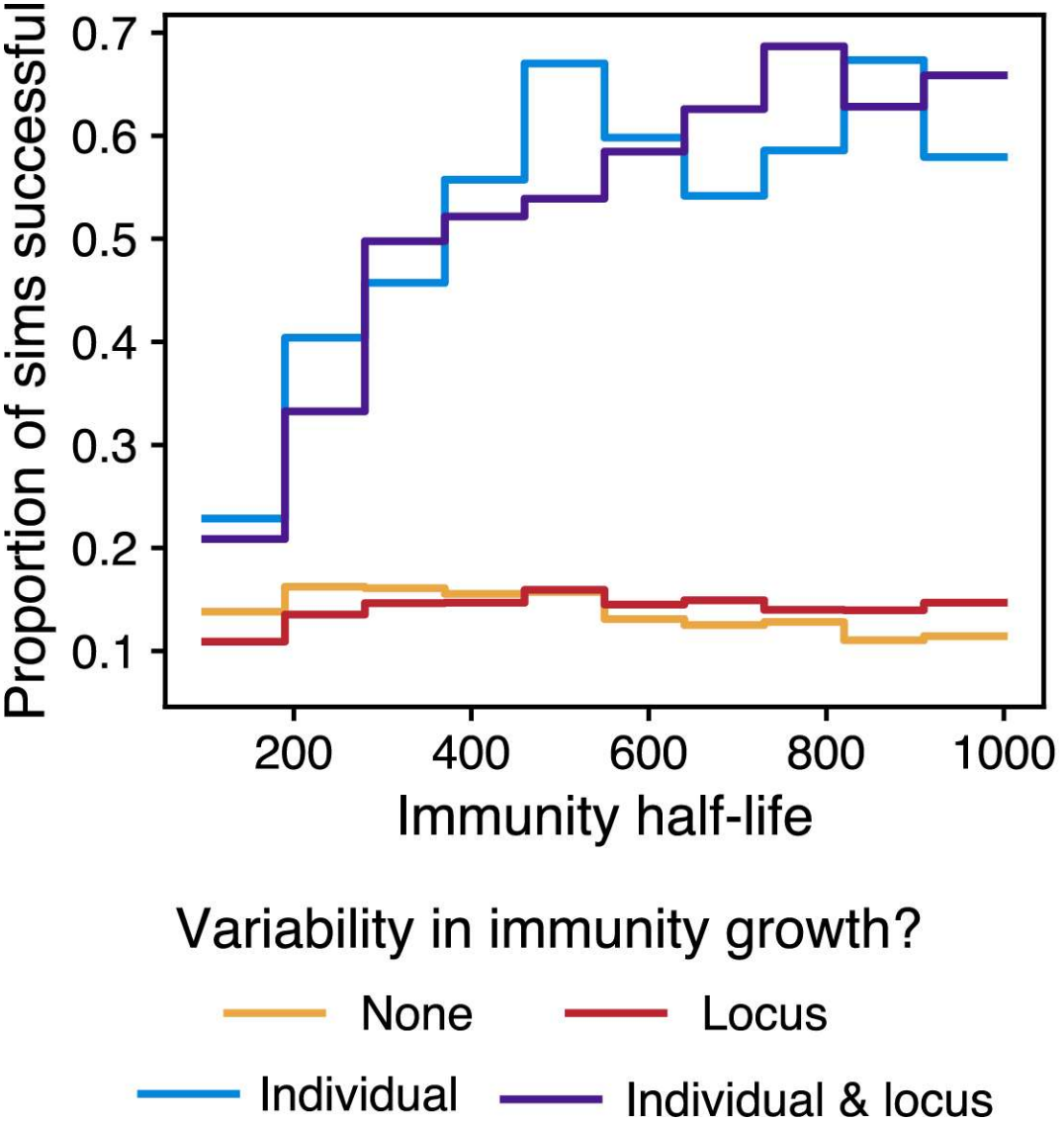
Proportion of simulations successful across immunity half-lives by model after fixing hyperparameters. From 500,000 simulations for each model, we plot the proportion of simulations successful (y-axis) across immunity half-life (x-axis) after fixing hyperparameters for each model, but prior to adjusting the remaining parameters. Lines are colored by each model’s variability in immunity growth rates.

**Fig 7.**
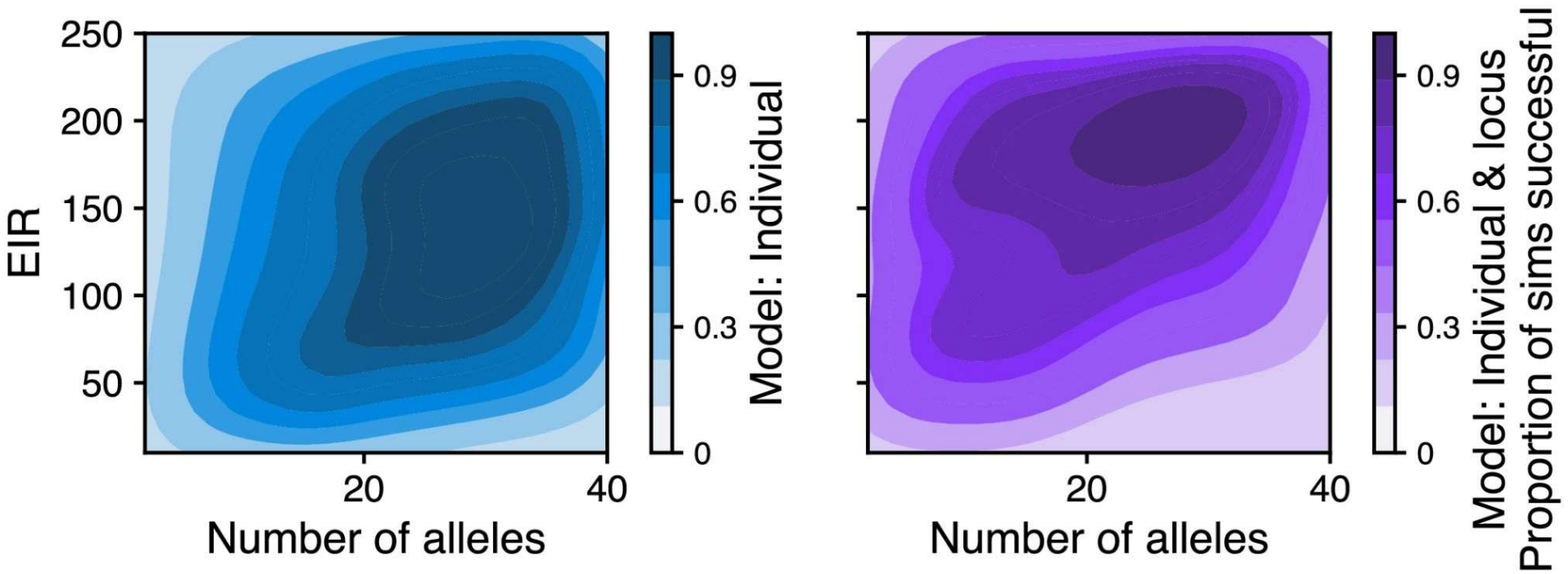
Density of successful simulations by EIR and number of alleles after fixing hyperparameters. For the model with individual variability (blue) and the model with individual and locus variability (purple), we plot the density of successful simulations by EIR (y-axis) and number of alleles (x-axis). Successful simulation densities are calculated after fixing hyperparameters, but prior to adjusting remaining parameters.

**Table 1:** Parameter ranges simulated and successful for *P. falciparum* model.

| **Parameter** | **Parameter description** | **Simulated parameter range** | **Model 1 (Same): Successful parameter range** | **Model 2 (Locus): Successful parameter range** | **Model 3 (Individual): Successful parameter range** | **Model 4 (Individual & Locus): Successful parameter range** |
|---|---|---|---|---|---|---|
| *eir* | entomologic inoculation rate | 10 - 250 | 10-250 | 10-250 | 10-250 | 10-250 |
| *a* | number of alleles | 2 - 40 | 5-40 | 5-40 | 15-30 | 8-20 |
| *l* | number of loci | 2 - 100 | 2-10 | 2-12 | 2-80 | 2-100 |
| *s* | allele frequency skew | 1 - 3 | 1.7-3 | 1.9-3 | 1-3 | 1-2.8 |
| *mz* | merozoite burst size | 0.1-10 | 0.1-10 | 0.01-10 | 1-10 | 0.01-10 |
| *mshape* | var of merozoite burst size | 0.2-2 | 1-2 | 0.2-2 | 0.2-2 | 0.2-2 |
| *rscale* | var of initial growth rate | 0.1-1 | 0.6-1 | 0.5-1 | 0.3-0.5 | 0.1-0.5 |
| *t<sub>1/2</sub>* | half life in days of immunity | 100-1000 | 300-1000 | 450-1000 | 500-1000 | 600-1000 |
| *r<sub>end</sub>* | growth rate at full immunity | -0.1 - -0.01 | -0.1 to -0.04 | -0.1 to -0.04 | -0.1 to -0.01 | -0.1 to -0.02 |
| *limm* | pre-erythrocytic immunity | 0.1-0.9 | 0.45-0.75 | 0.4-0.7 | 0.6-0.9 | 0.4-0.9 |
| *i<sub>effect</sub>* | mean immunity growth rate | 0.01-0.5 | 0.07-0.5 | 0.05-0.4 | 0.2-0.35 | N/A |
| *α* | controls shape of immunity growth rate distribution | 0.8-2 | 0.8-2 | 0.8-1.5 | 1-1.3 | N/A |
| *i<sub>effect individual</sub>* | mean immunity growth rate for individual | 0.01-0.5 | N/A | N/A | N/A | 0.3-0.5 |
| *i<sub>effect locus</sub>* | mean immunity growth rate for locus | 0.01-0.5 | N/A | N/A | N/A | 0.3-0.5 |
| *α<sub>individual</sub>* | controls shape of individual immunity growth rate distribution | 0.5-2 | N/A | N/A | N/A | 1.2-1.6 |
| *α<sub>locus</sub>* | controls shape of loci immunity growth rate distribution | 0.5-2 | N/A | N/A | N/A | 0.8-1.6 |
| *treatment* | Length of time treatment prevents new infection | 7-28 | 7-28 | 7-28 | 7-28 | 7-28 |

## References

1. Weiss, D. J. et al. Mapping the global prevalence, incidence, and mortality of Plasmodium falciparum and Plasmodium vivax malaria, 2000-22: a spatial and temporal modelling study. Lancet 405, 979–990 (2025).

2. Diptyanusa, A. & Zablon, K. N. Addressing budget reduction and reallocation on health-related resources during COVID-19 pandemic in malaria-endemic countries. Malar. J. 19, 411 (2020).

3. Gavi, S., Tapera, O., Mberikunashe, J. & Kanyangarara, M. Malaria incidence and mortality in Zimbabwe during the COVID-19 pandemic: analysis of routine surveillance data. Malar. J. 20, 233 (2021).

4. Dzianach, P. A. et al. Evaluating COVID-19-Related Disruptions to Effective Malaria Case Management in 2020-2021 and Its Potential Effects on Malaria Burden in Sub-Saharan Africa. Trop Med Infect Dis 8, (2023).

5. Seboka BT, Hailegebreal S, Kabthymer RH, Ali H, Yehualashet DE, Demeke AD. Impact of the COVID-19 Pandemic on Malaria Prevention in Africa: Evidence from COVID-19 Health Services Disruption Survey. Journal of Tropical Disease and Public Health 9, 287 (2021).

6. Balikagala, B. et al. Evidence of Artemisinin-Resistant Malaria in Africa. N. Engl. J. Med. 385, 1163–1171 (2021).

7. Asua, V. et al. Changing Prevalence of Potential Mediators of Aminoquinoline, Antifolate, and Artemisinin Resistance Across Uganda. J. Infect. Dis. 223, 985–994 (2021).

8. Uwimana, A. et al. Emergence and clonal expansion of in vitro artemisinin-resistant Plasmodium falciparum kelch13 R561H mutant parasites in Rwanda. Nat. Med. 26, 1602–1608 (2020).

9. Conrad, M. D. et al. Evolution of Partial Resistance to Artemisinins in Malaria Parasites in Uganda. N. Engl. J. Med. 389, 722–732 (2023).

10. Mihreteab, S. et al. Increasing Prevalence of Artemisinin-Resistant HRP2-Negative Malaria in Eritrea. N. Engl. J. Med. 389, 1191–1202 (2023).

11. Balmer, A. J. et al. Understanding the global rise of artemisinin resistance: Insights from over 100,000 samples. Elife 14, (2025).

12. Brhane, B. G. et al. Rising prevalence of Plasmodium falciparum Artemisinin partial resistance mutations in Ethiopia. Commun Med (Lond) 5, 297 (2025).

13. Rosenthal, P. J., Asua, V. & Conrad, M. D. Author Correction: Emergence, transmission dynamics and mechanisms of artemisinin partial resistance in malaria parasites in Africa. Nat Rev Microbiol 22, 385 (2024).

14. Juliano, J. J. et al. Prevalence of mutations associated with artemisinin partial resistance and sulfadoxine-pyrimethamine resistance in 13 regions in Tanzania in 2021: a cross-sectional survey. Lancet Microbe 5, 100920 (2024).

15. Ranson, H. & Lissenden, N. Insecticide Resistance in African Anopheles Mosquitoes: A Worsening Situation that Needs Urgent Action to Maintain Malaria Control. Trends Parasitol. 32, 187–196 (2016).

16. Okia, M. et al. Insecticide resistance status of the malaria mosquitoes: Anopheles gambiae and Anopheles funestus in eastern and northern Uganda. Malar. J. 17, 157 (2018).

17. Camara, S. et al. Mapping insecticide resistance in Anopheles gambiae (s.l.) from Côte d’Ivoire. Parasit. Vectors 11, 19 (2018).

18. Mzilahowa, T. et al. Increasing insecticide resistance in Anopheles funestus and Anopheles arabiensis in Malawi, 2011–2015. Malar. J. 15, 563 (2016).

19. Opondo, K. O. et al. Status of insecticide resistance in Anopheles gambiae (s.l.) of The Gambia. Parasit. Vectors 12, 287 (2019).

20. Munywoki, D. N., Kokwaro, E. D., Mwangangi, J. M., Muturi, E. J. & Mbogo, C. M. Insecticide resistance status in Anopheles gambiae (s.l.) in coastal Kenya. Parasit. Vectors 14, 207 (2021).

21. Riveron, J. M. et al. Multiple insecticide resistance in the major malaria vector Anopheles funestus in southern Ghana: implications for malaria control. Parasit. Vectors 9, 504 (2016).

22. Cisse, M. B. M. et al. Characterizing the insecticide resistance of Anopheles gambiae in Mali. Malar. J. 14, 327 (2015).

23. Wangrawa, D. W., Odero, J. O., Baldini, F., Okumu, F. & Badolo, A. Distribution and insecticide resistance profile of the major malaria vector Anopheles funestus group across the African continent. Med Vet Entomol 38, 119–137 (2024).

24. Dennis, T. P. W. et al. Cryptic population structure and insecticide resistance in Anopheles gambiae from the southern Democratic Republic of Congo. Sci Rep 14, 21782 (2024).

25. Sougoufara, S. et al. Biting by Anopheles funestus in broad daylight after use of long-lasting insecticidal nets: a new challenge to malaria elimination. Malar. J. 13, 125 (2014).

26. Govella, N. J., Johnson, P. C. D., Killeen, G. F. & Ferguson, H. M. Heritability of biting time behaviours in the major African malaria vector Anopheles arabiensis. Malar. J. 22, 238 (2023).

27. Russell, T. L. et al. Increased proportions of outdoor feeding among residual malaria vector populations following increased use of insecticide-treated nets in rural Tanzania. Malar J 10, 80 (2011).

28. Meyers, J. I. et al. Increasing outdoor host-seeking in Anopheles gambiae over 6 years of vector control on Bioko Island. Malaria Journal 15, 239 (2016).

29. Mukisa, M. C. et al. Analysis of the 24-h biting patterns and human exposures to malaria vectors in south-eastern Tanzania. Parasites & Vectors 17, 445 (2024).

30. RTS,S Clinical Trials Partnership. Efficacy and safety of RTS,S/AS01 malaria vaccine with or without a booster dose in infants and children in Africa: final results of a phase 3, individually randomised, controlled trial. Lancet 386, 31–45 (2015).

31. Datoo, M. M. et al. A phase III randomised controlled trial evaluating the malaria vaccine candidate R21/matrix-M^TM^ in African children. (2023) doi:10.2139/ssrn.4584076.

32. Duffy, P. E., Gorres, J. P., Healy, S. A. & Fried, M. Malaria vaccines: a new era of prevention and control. Nature Reviews Microbiology 22, 756–772 (2024).

33. Lerch, A. et al. Longitudinal tracking and quantification of individual Plasmodium falciparum clones in complex infections. Sci. Rep. 9, 3333 (2019).

34. Briggs, J. et al. Sex-based differences in clearance of chronic Plasmodium falciparum infection. Elife 9, (2020).

35. Early, A. M. et al. Host-mediated selection impacts the diversity of Plasmodium falciparum antigens within infections. Nat. Commun. 9, 1381 (2018).

36. Takala, S. L. et al. Extreme polymorphism in a vaccine antigen and risk of clinical malaria: implications for vaccine development. Sci. Transl. Med. 1, 2ra5 (2009).

37. Markwalter, C. F. et al. Symptomatic malaria enhances protection from reinfection with homologous Plasmodium falciparum parasites. PLoS Pathog. 19, e1011442 (2023).

38. Naung, M. T. et al. Protective immunity to clinical malaria is modified by the genetic diversity of *P. falciparum* antigens. medRxiv (2026) doi:10.64898/2026.01.30.26345157.

39. Gruenberg, M., Lerch, A., Beck, H.-P. & Felger, I. Amplicon deep sequencing improves Plasmodium falciparum genotyping in clinical trials of antimalarial drugs. Sci Rep 9, 17790 (2019).

40. Krishna, S. et al. Therapeutic efficacy of artemether-lumefantrine for the treatment of uncomplicated Plasmodium falciparum malaria in four malaria endemic states of India. Malar J 20, 229 (2021).

41. Neafsey, D. E. et al. Genetic Diversity and Protective Efficacy of the RTS,S/AS01 Malaria Vaccine. N. Engl. J. Med. 373, 2025–2037 (2015).

42. Doolan, D. L. et al. Profiling humoral immune responses to P. falciparum infection with protein microarrays. Proteomics 8, 4680–4694 (2008).

43. Chan, J.-A. et al. Antibody Targets on the Surface of Plasmodium falciparum–Infected Erythrocytes That Are Associated With Immunity to Severe Malaria in Young Children. J. Infect. Dis. 219, 819–828 (2018).

44. Tessema, S. K. et al. Protective Immunity against Severe Malaria in Children Is Associated with a Limited Repertoire of Antibodies to Conserved PfEMP1 Variants. Cell Host Microbe 26, 579–590.e5 (2019).

45. Andrade, C. M. et al. Increased circulation time of Plasmodium falciparum underlies persistent asymptomatic infection in the dry season. Nat. Med. 26, 1929–1940 (2020).

46. Nkhoma, S. C. et al. Co-transmission of Related Malaria Parasite Lineages Shapes Within-Host Parasite Diversity. Cell Host Microbe 27, 93–103.e4 (2020).

47. Rodriguez-Barraquer, I. et al. Quantification of anti-parasite and anti-disease immunity to malaria as a function of age and exposure. Elife 7, (2018).

48. Dondorp, A. M. et al. The relationship between age and the manifestations of and mortality associated with severe malaria. Clin. Infect. Dis. 47, 151–157 (2008).

49. Snow, R. W. et al. Relation between severe malaria morbidity in children and level of Plasmodium falciparum transmission in Africa. Lancet 349, 1650–1654 (1997).

50. Reyburn, H. et al. Association of transmission intensity and age with clinical manifestations and case fatality of severe Plasmodium falciparum malaria. JAMA 293, 1461–1470 (2005).

51. Okiro, E. A. et al. Age patterns of severe paediatric malaria and their relationship to Plasmodium falciparum transmission intensity. Malar. J. 8, 4 (2009).

52. Carneiro, I. et al. Age-patterns of malaria vary with severity, transmission intensity and seasonality in sub-Saharan Africa: a systematic review and pooled analysis. PLoS One 5, e8988 (2010).

53. Roca-Feltrer, A. et al. The age patterns of severe malaria syndromes in sub-Saharan Africa across a range of transmission intensities and seasonality settings. Malar. J. 9, 282 (2010).

54. Rodriguez-Barraquer, I. et al. Quantifying Heterogeneous Malaria Exposure and Clinical Protection in a Cohort of Ugandan Children. J. Infect. Dis. 214, 1072–1080 (2016).

55. Olsen, R. W. et al. Natural and Vaccine-Induced Acquisition of Cross-Reactive IgG-Inhibiting ICAM-1-Specific Binding of a Plasmodium falciparum PfEMP1 Subtype Associated Specifically with Cerebral Malaria. Infect. Immun. 86, (2018).

56. Kanoi, B. N. et al. Comprehensive analysis of antibody responses to Plasmodium falciparum erythrocyte membrane protein 1 domains. Vaccine 36, 6826–6833 (2018).

57. Kanoi, B. N. et al. Global Repertoire of Human Antibodies Against Plasmodium falciparum RIFINs, SURFINs, and STEVORs in a Malaria Exposed Population. Front. Immunol. 11, 893 (2020).

58. Raghavan, M. et al. Antibodies to repeat-containing antigens in Plasmodium falciparum are exposure-dependent and short-lived in children in natural malaria infections. Elife 12, (2023).

59. Ross, A. et al. Estimating the numbers of malaria infections in blood samples using high-resolution genotyping data. PLoS One 7, e42496 (2012).

60. Early, A. M. et al. Detection of low-density Plasmodium falciparum infections using amplicon deep sequencing. Malar. J. 18, 1–13 (2019).

61. LaVerriere, E. et al. Design and implementation of multiplexed amplicon sequencing panels to serve genomic epidemiology of infectious disease: A malaria case study. Molecular Ecology Resources 22, 2285–2303 (2022).

62. Kamya, M. R. et al. Malaria transmission, infection, and disease at three sites with varied transmission intensity in Uganda: implications for malaria control. Am. J. Trop. Med. Hyg. 92, 903–912 (2015).

63. Dorsey G, Kamya M, Greenhouse B, et al. Dataset: PRISM Cohort. Malaria transmission, infection, and disease at three sites with varied transmission intensity in Uganda: implications for malaria control. https://doi.org/ClinEpiDB rel. 5 (2018).

64. Camponovo, F. et al. Mechanistic within-host models of the asexual Plasmodium falciparum infection: a review and analytical assessment. Malar. J. 20, 309 (2021).

65. McKenzie, F. E. & Bossert, W. H. An integrated model of Plasmodium falciparum dynamics. J. Theor. Biol. 232, 411–426 (2005).

66. Molineaux, L. et al. Plasmodium falciparum parasitaemia described by a new mathematical model. Parasitology 122, 379–391 (2001).

67. Childs, L. M. & Buckee, C. O. Dissecting the determinants of malaria chronicity: why within-host models struggle to reproduce infection dynamics. J. R. Soc. Interface 12, 20141379 (2015).

68. Pinkevych, M. et al. The dynamics of naturally acquired immunity to Plasmodium falciparum infection. PLoS Comput. Biol. 8, e1002729 (2012).

69. Mabbott, N. A. The Influence of Parasite Infections on Host Immunity to Co-infection With Other Pathogens. Front Immunol 9, 2579 (2018).

70. Hughes, S. & Kelly, P. Interactions of malnutrition and immune impairment, with specific reference to immunity against parasites. Parasite Immunol 28, 577–588 (2006).

71. Nyakeriga, A. M., Troye-Blomberg, M., Chemtai, A. K., Marsh, K. & Williams, T. N. Malaria and nutritional status in children living on the coast of Kenya. Am J Clin Nutr 80, 1604–1610 (2004).

72. Tchum, S. K. et al. Impact of IgG response to malaria-specific antigens and immunity against malaria in pre-school children in Ghana. A cluster randomized, placebo-controlled trial. PLOS ONE 16, e0253544 (2021).

73. Kakande, E. et al. Associations between red blood cell variants and malaria among children and adults from three areas of Uganda: a prospective cohort study. Malar. J. 19, 21 (2020).

74. Bretscher, M. T. et al. The duration of chemoprophylaxis against malaria after treatment with artesunate-amodiaquine and artemether-lumefantrine and the effects of pfmdr1 86Y and pfcrt 76T: a meta-analysis of individual patient data. BMC Medicine 18, 47 (2020).

75. Stepniewska, K. et al. In Vivo Assessment of Drug Efficacy against Plasmodium falciparum Malaria: Duration of Follow-Up. Antimicrobial Agents and Chemotherapy (2004) doi:10.1128/aac.48.11.4271-4280.2004.

76. White, N. J., van Vugt, M. & Ezzet, F. D. Clinical Pharmacokinetics and Pharmacodynamics of Artemether-Lumefantrine. Clinical Pharmacokinetics 37, 105–125 (2012).

77. Felger, I. et al. The Dynamics of Natural Plasmodium falciparum Infections. PLOS ONE 7, e45542 (2012).

78. Katureebe, A. et al. Measures of Malaria Burden after Long-Lasting Insecticidal Net Distribution and Indoor Residual Spraying at Three Sites in Uganda: A Prospective Observational Study. PLOS Medicine 13, e1002167 (2016).

79. Nankabirwa, J. I. et al. Malaria Transmission, Infection, and Disease following Sustained Indoor Residual Spraying of Insecticide in Tororo, Uganda. Am. J. Trop. Med. Hyg. 103, 1525–1533 (2020).

80. Valletta, J. J. & Recker, M. Identification of immune signatures predictive of clinical protection from malaria. PLoS Comput. Biol. 13, e1005812 (2017).

81. Zehner, N. et al. Age-Related Changes in Malaria Clinical Phenotypes During Infancy Are Modified by Sickle Cell Trait. Clin. Infect. Dis. 73, 1887–1895 (2021).

82. Lell, B. et al. Impact of Sickle Cell Trait and Naturally Acquired Immunity on Uncomplicated Malaria after Controlled Human Malaria Infection in Adults in Gabon. Am. J. Trop. Med. Hyg. 98, 508–515 (2018).

83. Addy, J. W. G. et al. 10-year longitudinal study of malaria in children: Insights into acquisition and maintenance of naturally acquired immunity. Wellcome Open Res 6, 79 (2021).

84. Quintana, M. D. P. et al. Antibodies in children with malaria to PfEMP1, RIFIN and SURFIN expressed at the Plasmodium falciparum parasitized red blood cell surface. Sci. Rep. 8, 3262 (2018).

85. Hansen, E. & Buckee, C. O. Modeling the human infectious reservoir for malaria control: does heterogeneity matter? Trends Parasitol. 29, 270–275 (2013).

86. Stadler, E. et al. Evidence for exposure dependent carriage of malaria parasites across the dry season: modelling analysis of longitudinal data. Malar. J. 22, 42 (2023).

87. Kwiatkowski, D. & Nowak, M. Periodic and chaotic host-parasite interactions in human malaria. Proceedings of the National Academy of Sciences 88, 5111–5113 (1991).

88. Zhang, X. et al. A coordinated transcriptional switching network mediates antigenic variation of human malaria parasites. (2022) doi:10.7554/eLife.83840.

89. Collins, W. E. & Jeffery, G. M. A retrospective examination of sporozoite- and trophozoite-induced infections with Plasmodium falciparum: development of parasitologic and clinical immunity during primary infection. Am J Trop Med Hyg 61, 4– 19 (1999).

90. Collins, W. E. & Jeffery, G. M. A retrospective examination of secondary sporozoite- and trophozoite-induced infections with Plasmodium falciparum: development of parasitologic and clinical immunity following secondary infection. Am J Trop Med Hyg 61, 20–35 (1999).

91. Collins, W. E. & Jeffery, G. M. A retrospective examination of the patterns of recrudescence in patients infected with Plasmodium falciparum. Am J Trop Med Hyg 61, 44–48 (1999).

92. Dorsey G, Kamya M, Greenhouse B, et al. Dataset: PRISM2 Cohort. Malaria Transmission, Infection, and Disease following Sustained Indoor Residual Spraying of Insecticide in Tororo, Uganda. Malaria Transmission, Infection, and Disease following Sustained Indoor Residual Spraying of Insecticide in Tororo, Uganda. https://doi.org/ClinEpiDB rel. 28 (2023).

93. Kilama, M. et al. Estimating the annual entomological inoculation rate for Plasmodium falciparum transmitted by Anopheles gambiae s.l. using three sampling methods in three sites in Uganda. Malar. J. 13, 111 (2014).

94. Katrak, S. et al. Performance of Loop-Mediated Isothermal Amplification for the Identification of Submicroscopic Plasmodium falciparum Infection in Uganda. Am. J. Trop. Med. Hyg. 97, 1777–1781 (2017).

95. Walakira, A. et al. Marked variation in prevalence of malaria-protective human genetic polymorphisms across Uganda. Infect. Genet. Evol. 55, 281–287 (2017).

96. Teyssier, N. B. et al. Optimization of whole-genome sequencing of Plasmodium falciparum from low-density dried blood spot samples. Malar. J. 20, 116 (2021).

97. Hofmann, N. et al. Ultra-sensitive detection of Plasmodium falciparum by amplification of multi-copy subtelomeric targets. PLoS Med. 12, e1001788 (2015).

98. Miller, R. H. et al. A deep sequencing approach to estimate Plasmodium falciparum complexity of infection (COI) and explore apical membrane antigen 1 diversity. Malar. J. 16, 1–15 (2017).

99. Hathaway, N. J., Parobek, C. M., Juliano, J. J. & Bailey, J. A. SeekDeep: single-base resolution de novo clustering for amplicon deep sequencing. Nucleic Acids Res. 46, e21 (2018).

100. Koepfli, C. & Mueller, I. Malaria Epidemiology at the Clone Level. Trends Parasitol. 33, 974–985 (2017).

101. Duan, J. et al. Population structure of the genes encoding the polymorphic Plasmodium falciparum apical membrane antigen 1: Implications for vaccine design. Proc. Natl. Acad. Sci. U. S. A. 105, 7857–7862 (2008).

## References

1. Camponovo, F. et al. Mechanistic within-host models of the asexual Plasmodium falciparum infection: a review and analytical assessment. Malar. J. 20, 309 (2021).

2. Rovira-Graells, N. et al. Transcriptional variation in the malaria parasite Plasmodium falciparum. Genome Res 22, 925–938 (2012).

3. Lerch, A. et al. Longitudinal tracking and quantification of individual Plasmodium falciparum clones in complex infections. Sci Rep 9, 3333 (2019).

4. Ross, A. et al. Estimating the numbers of malaria infections in blood samples using high-resolution genotyping data. PLoS One 7, e42496 (2012).

5. Briggs, J. et al. Sex-based differences in clearance of chronic infection. Elife 9, (2020).

6. Naung, M. T. et al. Global diversity and balancing selection of 23 leading Plasmodium falciparum candidate vaccine antigens. PLOS Computational Biology 18, e1009801 (2022).

7. Florens, L. et al. A proteomic view of the Plasmodium falciparum life cycle. Nature 419, 520–526 (2002).

8. Pinkevych, M. et al. The dynamics of naturally acquired immunity to Plasmodium falciparum infection. PLoS Comput. Biol. 8, e1002729 (2012).

9. McKenzie, F. E. & Bossert, W. H. An integrated model of Plasmodium falciparum dynamics. J. Theor. Biol. 232, 411–426 (2005).

10. Collins, W. E. & Jeffery, G. M. A retrospective examination of the patterns of recrudescence in patients infected with Plasmodium falciparum. Am. J. Trop. Med. Hyg. 61, 44–48 (1999).

11. Collins, W. E. & Jeffery, G. M. A retrospective examination of sporozoite- and trophozoite-induced infections with Plasmodium falciparum: development of parasitologic and clinical immunity during primary infection. Am. J. Trop. Med. Hyg. 61, 4–19 (1999).

12. Collins, W. E. & Jeffery, G. M. A retrospective examination of secondary sporozoite- and trophozoite-induced infections with Plasmodium falciparum: development of parasitologic and clinical immunity following secondary infection. Am. J. Trop. Med. Hyg. 61, 20–35 (1999).

13. Smith, J. D. et al. Switches in expression of Plasmodium falciparum var genes correlate with changes in antigenic and cytoadherent phenotypes of infected erythrocytes. Cell 82, 101–110 (1995).

14. Wockner, L. F. et al. Growth Rate of Plasmodium falciparum: Analysis of Parasite Growth Data from Malaria Volunteer Infection Studies. J. Infect. Dis. 221, 963 (2019).

15. Rodriguez-Barraquer, I. et al. Quantification of anti-parasite and anti-disease immunity to malaria as a function of age and exposure. Elife 7, (2018).

16. Bretscher, M. T. et al. The duration of chemoprophylaxis against malaria after treatment with artesunate-amodiaquine and artemether-lumefantrine and the effects of pfmdr1 86Y and pfcrt 76T: a meta-analysis of individual patient data. BMC Medicine 18, 47 (2020).

17. Raghavan, M. et al. Antibodies to repeat-containing antigens in Plasmodium falciparum are exposure-dependent and short-lived in children in natural malaria infections. Elife 12, (2023).

18. Kakande, E. et al. Associations between red blood cell variants and malaria among children and adults from three areas of Uganda: a prospective cohort study. Malar. J. 19, 21 (2020).

19. Carneiro, I. et al. Age-patterns of malaria vary with severity, transmission intensity and seasonality in sub-Saharan Africa: a systematic review and pooled analysis. PLoS One 5, e8988 (2010).

